# GraftScope: Integrating Cell-Free DNA Methylation with Multi-Agent Clinical Reasoning for Diagnosis of Liver Graft Injury

**DOI:** 10.64898/2026.12.07.26369688

**Authors:** Soumita Ghosh, Cristina Baciu, Elisa Pasini, Chris Shi, Sara Naimimohasses, Sandra Fischer, Sandra Holdsworth, Bima J. Hasjim, Daniel D. De Carvalho, Björn Hartleben, Jakob Nikolas Kather, Bastian Engel, Richard Taubert, Elmar Jaeckel, Mamatha Bhat

**Affiliations:** Ajmera Transplant Centre, University Health Network, Toronto, ON, Canada; Division of Gastroenterology & Hepatology, Department of Medicine, University of Toronto, Toronto, ON, Canada; Department of Pathology, University Health Network, Toronto, ON, Canada; Canadian Donation and Transplantation Research Program, University of Alberta, Edmonton, AB, Canada; UC Irvine, CA, USA; Princess Margaret Cancer Centre, University Health Network, Toronto, ON, Canada; Institute of Pathology, Hannover Medical School, Hannover, Germany; Department of Medicine I, Faculty of Medicine and University Hospital Carl Gustav Carus, TUD Dresden University of Technology, Dresden, Germany; Else Kroener Fresenius Centre for Digital Health, Faculty of Medicine and University Hospital Carl Gustav Carus, TUD Dresden University of Technology, Dresden, Germany; Medical Oncology, National Centre for Tumor Diseases (NCT), University Hospital Heidelberg, Heidelberg, Germany; Pathology & Data Analytics, Leeds Institute of Medical Research at St James’s, University of Leeds, Leeds, United Kingdom of Great Britain and Northern Ireland (the); Department of Gastroenterology, Hepatology, Infectious Diseases and Endocrinology, Hannover Medical School, Hannover, Germany; Division of Gastroenterology and Hepatology, University Health Network, Toronto, ON, Canada; Toronto General Research Institute, University Health Network, Toronto, ON, Canada

**Keywords:** liver transplantation, cell-free DNA methylation, T-cell-mediated rejection, metabolic dysfunction associated steatohepatitis, machine learning, artificial intelligence

## Abstract

**Background & Aims:** Graft injury from T-cell mediated rejection (TCMR) and metabolic dysfunction-associated steatohepatitis (MASH-LT) compromises long-term outcomes of liver transplantation (LT). Both conditions require different therapeutic approaches, and currently, biopsy is the only means to distinguish them. We developed GraftScope, an AI tool that integrates plasma cell-free DNA (cfDNA) methylation for cause-specific diagnosis of liver graft injury with multi-agent clinical reasoning for therapeutic recommendations.

**Methods:** This two-centre study included 214 LT recipients from University Health Network (UHN), Toronto, and Hannover Medical School, Germany. We profiled genome-wide cfDNA methylation in 125 LT recipients. We resolved tissue-of-origin signals by non-negative matrix factorization and validated them in TCMR biopsies. To develop a rapid point-of-care tool for clinical translation, we distilled discovery findings into a nine-locus methylation panel, integrated it with clinical variables, and evaluated it in 89 UHN recipients. A multi-agent clinical interpretation workflow generated case-specific reasoning and assessed agreement between the model prediction and the observed biochemical phenotype

**Results:** The discovery XGBoost classifier achieved a weighted AUROC of 0.94 (95% CI, 0.89-0.98) to distinguish graft MASH-LT versus TCMR. Immune-enriched cfDNA was higher in TCMR (AUROC, 0.72), whereas hepatocyte-enriched cfDNA was higher in MASH-LT (AUROC, 0.67). The multimodal nine-locus model achieved an AUROC of 0.80 (95% CI, 0.70-0.89) and accuracy of 0.76. The multi-agent workflow identified conflicts with liver biochemistry twice as often among incorrect predictions (67% vs 31%; P=0.005).

**Conclusions:** Plasma cfDNA methylation distinguished immune-mediated from metabolic liver graft injury, and a nine-locus panel retained this diagnostic signal. GraftScope combines cause-specific classification with multi-agent clinical interpretation that synthesizes supporting and opposing evidence, safety considerations, and cases requiring closer review.

## Introduction

Liver transplantation (LT) is a life-saving treatment for end-stage liver disease.^1^ However, progressive graft injury leading to fibrosis and cirrhosis compromises long-term survival in nearly one-quarter of LT recipients.^2^ T-cell–mediated rejection (TCMR) and post-transplant metabolic dysfunction-associated steatohepatitis (MASH-LT) are the most common causes of long-term liver graft injury. They present with similar biochemical abnormalities but require fundamentally different management: treatment of rejection focuses on restoring adequate immunosuppression, whereas MASH-LT requires metabolic risk modification and avoidance of unnecessary immunosuppressive escalation.^3–6^ Misclassification may delay treatment of rejection or expose recipients with metabolic injury to additional infectious, renal, cardiometabolic, and oncologic risks in the long term.^7–9^ Immunosuppression must be individualized to optimize long-term survival, which requires distinguishing immune-mediated graft injury, requiring intensified immunosuppression, from MASH-LT, for which additional exposure may be harmful.^3,10^

Current non-invasive tests do not reliably resolve this etiologic ambiguity. Serum aminotransferases are nonspecific, while donor-derived cell-free DNA primarily reflects the presence and extent of graft injury rather than its cause^11^. A liver biopsy therefore remains the reference standard, but its procedural risks limit repeated assessment.

Cell-free DNA (cfDNA) methylation may provide greater biological specificity because methylation patterns retain information about the cell and tissue of origin of circulating DNA.^12–16^ In LT recipients, methylation-based deconvolution has distinguished hepatocellular from biliary allograft injury,^17^ while studies in cardiac and kidney transplantation have identified tissue-injury and rejection-associated signals.^18,19^ These findings support extending cfDNA methylation beyond tissue-of-origin inference toward discrimination of clinically actionable graft-injury etiologies.

We therefore developed GraftScope, an integrated framework using plasma cfDNA methylation for non-invasive, cause-specific classification of liver graft injury followed by multi-agentic clinical reasoning. We characterized genome-wide methylation signals biologically through tissue-of-origin analysis and distilled them into a nine-locus panel, combined with routinely available clinical variables, for evaluation in an independent cohort. We then implemented a clinician-in-the-loop, multi-agent layer that contextualizes model predictions, assesses molecular-clinical coherence, applies safety guardrails, and flags discordant cases for further review.

## Materials and Methods

### Study design and patient cohorts

We enrolled adult liver transplant recipients at University Health Network and Hannover Medical School. Eligibility required plasma collection within six months of a clinically indicated or surveillance liver biopsy, an interpretable histological diagnosis, and written informed consent. The discovery cohort included recipients with TCMR, MASH-LT, and control (CTRL-LT) cases. The validation cohort comprised distinct UHN recipients with TCMR and MASH-LT. Exclusion criteria were mixed histological findings, MASH with Non-alcoholic Fatty Liver Disease Activity Score (NAS) <3, ongoing infection, biliary or vascular graft complications, retransplantation, or prior multi-organ transplantation.

Patients were classified using predefined histological and clinical criteria. CTRL-LT required stable graft function, normal or near-normal liver biochemistry, and no rejection, steatohepatitis, or significant fibrosis on biopsy. MASH-LT required ≥5% steatosis with lobular inflammation and hepatocyte ballooning, without acute or chronic rejection. TCMR was diagnosed and graded according to the Banff criteria and included early and late rejection episodes.^20,21^

The study was approved by the UHN Research Ethics Board (REB# 19-6284) and the Ethics Committee at Hannover Medical School (protocol number 933 for project Z2 of the comprehensive research center 738; MHH Ethikkommission, Hannover, Germany). Research was conducted in accordance with the Declaration of Helsinki and the Declaration of Istanbul.

### Statistical Analysis

We summarized continuous variables as the median (interquartile range) and categorical variables as counts (percentages). We compared continuous variables using the Wilcoxon rank-sum test for two groups and the Kruskal-Wallis test for more than two groups. Categorical variables were compared using Pearson’s chi-square test with Monte Carlo simulated p-values based on 10,000 replicates.

To assess potential temporal and sample-handling effects in the targeted-panel cohort, we examined associations between methylation at each of the nine loci and time since transplantation or sample-storage duration using Spearman correlation. We also evaluated time-since-transplant associations within each diagnostic group using linear regression adjusted for diagnosis. P-values were corrected across the nine loci using the Benjamini-Hochberg false-discovery rate.

### cfDNA methylation profiling and feature generation

Plasma cfDNA methylation was profiled by cell-free methylated DNA immunoprecipitation sequencing (cfMeDIP-seq) and quantified across genome-wide windows.^22^ Liver tissue from five recipients was profiled using enzymatic methylation sequencing (EM-seq) for tissue-level comparison.^23^ Sample processing and quality control are detailed in the **Supplementary Methods**.

### Discovery machine learning model development, evaluation and interpretability

Six classifiers were compared: XGBoost, random forest, elastic-net logistic regression, support vector machine, a supervised contrastive model, and a neural network. Generalization performance was estimated using five-fold cross-validation, with Boruta feature selection repeated within each training fold^24^. Performance measures included AUROC, accuracy, F1 score, sensitivity, positive predictive value, and negative predictive value; AUROC confidence intervals were calculated across folds. XGBoost was selected based on its combined classification performance and class-specific TreeSHAP^25^ interpretability, rather than statistical superiority in AUROC. Within the same discovery cohort, a fixed stratified 70:30 training-test split was used for discovery-stage feature selection, held-out evaluation, SHAP interpretation, and nomination of loci for targeted-panel development. All feature selection and panel development were confined to the discovery cohort.

### Tissue-of-origin deconvolution

Tissue-of-origin signals in cfDNA methylation profiles were deconvoluted using non-negative matrix factorization (NMF) followed by non-negative least-squares (NNLS) refitting. Twenty-four stable components were annotated using cell-type-specific unmethylated regions from the Loyfer human methylome atlas.^13^ We derived cell-type scores from component proportions enriched for each cell type and compared them across diagnostic groups using Mann-Whitney U tests and AUROC analysis. For tissue-level validation, we performed reference-based UXM fragment deconvolution on whole-genome EM-seq data from five TCMR biopsies. Additional procedures are detailed in the **Supplementary Methods**.

### Targeted panel development and validation

We ranked the 201 Boruta-selected methylation windows across 40 repeated stratified 80:20 resamples using four class-weighted linear classifiers. Held-out permutation importance and SHAP values were used to measure consensus importance and selection stability. Loci were prioritized using a prespecified composite score incorporating these measures, gene annotation, liver expression, pathway relevance, coding status, and genomic location. The component weights and plausibility bonuses are provided in the **Supplementary Methods**.

After adjustment for clinical covariates, redundant loci were removed by Spearman correlation pruning (|ρ|≥0.90). Panels of 5-12 loci were evaluated using sequential floating forward selection and five-fold cross-validation. The final assay comprised nine amplicons targeting six genomic regions: LRRFIP1, CCNC, ESRRB, and VMO1, and two long non-coding RNA regions on chromosomes 10 and 12. All selection procedures used discovery-cohort data only.

The panel was evaluated in 89 recipients using an XGBoost model integrating methylation measurements with routinely available clinical variables. Performance was estimated by five-fold cross-validation.

### Targeted bisulfite sequencing

Input cfDNA was quantified using the Qubit High Sensitivity DNA Assay and bisulfite-converted using the EpiTect Fast DNA Bisulfite Kit. We prepared libraries using a custom QIAseq Targeted DNA Methyl Panel comprising nine amplicons across six genomic regions and sequenced them on an Illumina MiSeq at the Princess Margaret Genomics Centre.

Reads were adapter- and quality-trimmed using Trim Galore (Phred cutoff, 20; minimum length, 20 bp) and aligned to the GRCh38 human reference genome using Bismark with Bowtie2. CpG methylation percentages and read depths were generated using the Bismark methylation extractor in comprehensive paired-end mode. Further details on panel design, bisulfite conversion, library preparation, sequencing, and alignment parameters are provided in the **Supplementary Methods**.

### Clinician-in-the-loop multi-agent reporting framework

We developed a seven-agent reporting workflow to place classifier predictions in clinical context and identify discordance between the predicted diagnosis and the observed biochemical phenotype. The agents integrated class probabilities and SHAP attributions with liver biochemistry, immunosuppressive exposure, time after transplantation, clinical-note patterns, and transplant-specific protocols. Through role-specialized reasoning, they summarized evidence supporting and opposing the predicted diagnosis, identified competing injury patterns, retrieved relevant management context, and assembled a clinician-facing report.^26^

Deterministic criteria based on liver-enzyme thresholds, biochemical patterns, and the predicted class governed the biochemical-coherence flag. The language-model agents reasoned over the clinical and molecular evidence but could not modify the flag, model probabilities, SHAP values, or safety rules. GPT-5.1 synthesized the agents’ case-specific analyses into structured reports, with safeguards prohibiting exact medication dosing and requiring transplant-hepatologist review.

Report integrity was assessed using automated checks of predicted classes, probabilities, feature-attribution consistency, deterministic flags, and safety constraints. The association between discordance flags and classification errors was evaluated using a risk ratio, 95% confidence interval, and Fisher’s exact test.

### Comparison of reporting architectures

We compared the seven-agent workflow with single-agent and purely rule-based reporting approaches across the 89 targeted-panel cases. Each approach received the same model predictions, SHAP attributions, clinical variables, protocol rules, and retrieved clinical context. The single-agent approach generated the complete narrative in one language-model call, whereas the rule-based approach used deterministic templates without language-model generation. Automated checks evaluated diagnostic agreement, protocol and clinical-rule consistency, grounding, internal consistency, safety and completeness. Differences were evaluated at the patient level using paired bootstrap confidence intervals.

We also evaluated report quality in a balanced random subset of 30 cases using a blinded LLM-as-a-judge (GPT-5.4). For each case, the multi-agent and single-agent reports were presented in both possible orders. The judge evaluated for unsupported statements, contradictions, completeness, expression of uncertainty, reasoning quality, and overall preference. Preference was summarized at the patient level, with preferences that changed after reversing the report order classified as order-dependent.

We performed additional analyses to examine the robustness and modularity of the two approaches. To simulate a clinician-directed update, we deliberately changed the structured tacrolimus trough classification and target range for each case. We then reran the multi-agent workflow on the downstream report component only, while regenerating the single-agent report in full. We assessed whether the correction was incorporated, how much unrelated report content changed, and the time required to produce the revised report. We also examined the effect of removing the reasoning, coherence, protocol, clinical-note, or safety component individually, while retaining the deterministic safety controls. Finally, selected clinical inputs were withheld to determine whether each approach recognized the missing information, avoided reproducing the withheld values, maintained its safety requirements, and still produced a report.

Figure 1 illustrates the overall study **workflow**. Supplementary Methods detail additional methods, including sample processing, molecular profiling, and analysis steps.

**Figure 1.**
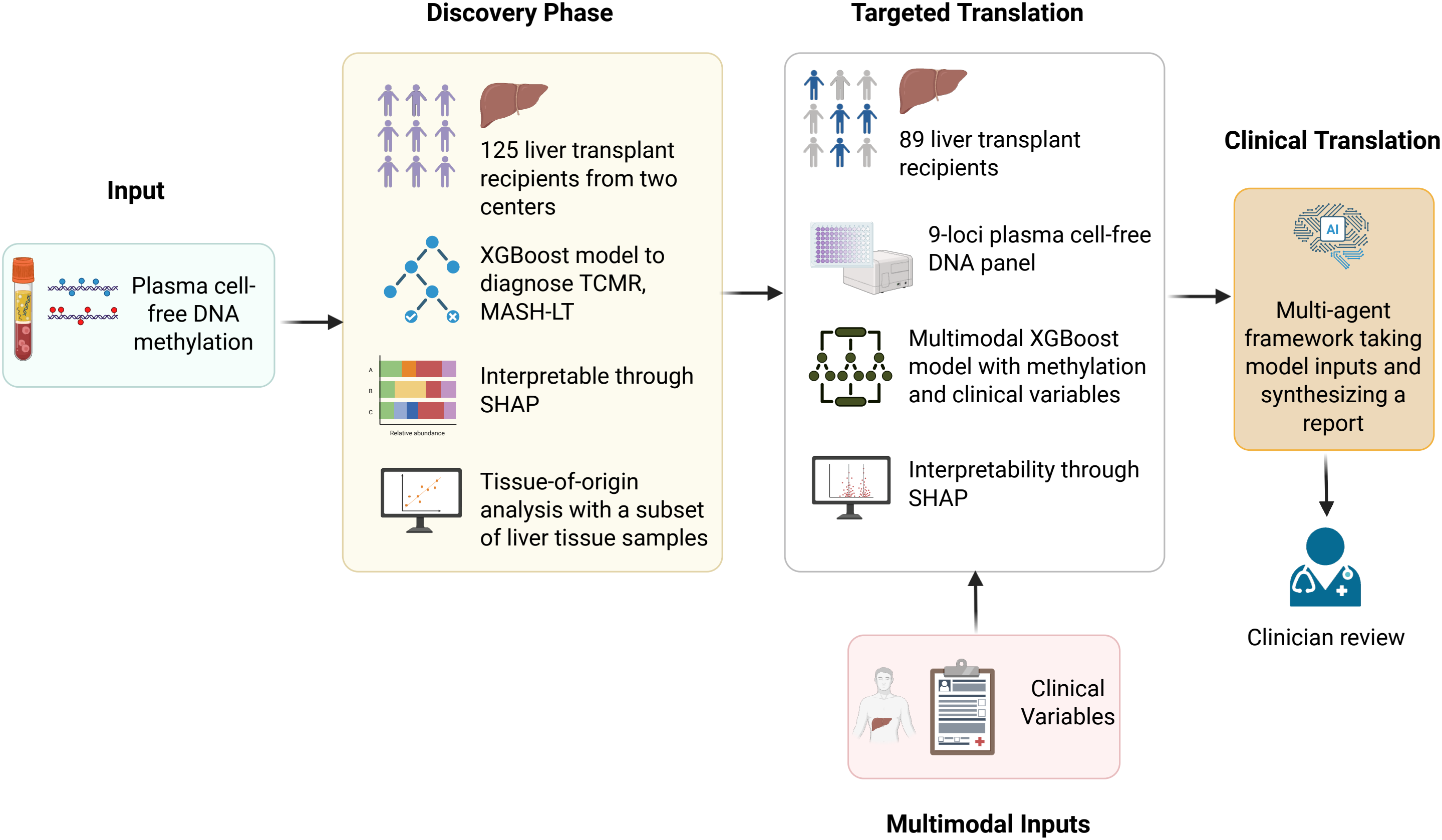
Study overview: a multimodal, interpretable AI framework for the non-invasive, etiology-specific diagnosis of liver-graft injury. Plasma cell-free DNA (cfDNA) methylation and routinely collected clinical and laboratory variables serve as multimodal inputs across three phases. Discovery phase: genome-wide cfDNA methylation data from 125 liver-transplant recipients at two centres are used to compare classifiers for distinguishing T-cell-mediated rejection (TCMR), MASH post-transplant (MASH-LT), and stable graft function (CTRL-LT). Predictions are interpreted using SHAP feature attribution and corroborated by tissue-of-origin deconvolution in a subset of matched liver tissue samples. Targeted validation phase: a reduced nine-locus cfDNA methylation panel combined with clinical variables is evaluated in an independent cohort of 89 recipients using a multimodal XGBoost classifier (TCMR vs MASH-LT), with SHAP-based interpretation. Clinical-translation phase: a multi-agent framework synthesizes model outputs into a structured, clinician-facing report, with a transplant hepatologist reviewing all outputs before any clinical action (clinician-in-the-loop).

## Results

### Clinical Characterization of the Discovery and Validation Cohorts

Clinical and laboratory characteristics are summarized in **Table 1** and **Supplementary Tables 1-2**. The discovery cohort included 125 recipients, comprising 50 TCMR, 30 MASH-LT, and 45 CTRL-LT cases, whereas the validation cohort comprised 89 UHN graft injury cases (55 TCMR and 34 MASH-LT). In the cohort-level comparison (**Table 1**), sex distribution and overall time from transplant to sampling were similar between the cohorts (p = 0.89 and p = 0.65, respectively), while validation recipients were modestly older (median 56 vs 53 years, p = 0.025). The validation cohort contained no controls. Consistent with this composition, the validation cohort showed higher liver biochemistry (ALP, ALT, and AST; all p < 0.05) and a greater prevalence of diabetes (40.7% vs 25.6%, p = 0.024), and a lower serum creatinine (p = 0.006). In the phenotype-stratified comparisons (**Supplementary Tables 1 and 2**), MASH-LT cases had higher BMI and diabetes prevalence, whereas TCMR cases demonstrated higher liver enzyme levels.

**Table 1:** Patient characteristics of the Discovery and Validation cohorts.

| **Characteristic** | **Discovery**<br>N = 125<sup>1</sup> | **Validation**<br>N = 89<sup>1</sup> | **p-value**<sup>2</sup> |
|---|---|---|---|
| **Center** |  |  | <0.001 |
| Hannover | 70 (56.0%) | 0 (0.0%) |  |
| UHN | 55 (44.0%) | 89 (100.0%) |  |
| **Graft phenotype** |  |  | <0.001 |
| Ctrl-LT | 45 (36.0%) | 0 (0.0%) |  |
| MASH-LT | 30 (24.0%) | 34 (38.2%) |  |
| TCMR | 50 (40.0%) | 55 (61.8%) |  |
| **Recipient age, years** |  |  | 0.025 |
| Median (Q1, Q3) | 53.0 (43.0, 61.0) | 56.0 (47.0, 64.0) |  |
| Unknown | 0 | 1 |  |
| **Sex** |  |  | 0.886 |
| Female | 46 (36.8%) | 31 (35.2%) |  |
| Male | 79 (63.2%) | 57 (64.8%) |  |
| Unknown | 0 | 1 |  |
| **BMI, kg/m<sup>2</sup>** |  |  | 0.072 |
| Median (Q1, Q3) | 27.0 (22.1, 30.9) | 28.5 (24.8, 32.3) |  |
| Unknown | 22 | 4 |  |
| **Diabetes** |  |  | 0.024 |
| No | 93 (74.4%) | 51 (59.3%) |  |
| Yes | 32 (25.6%) | 35 (40.7%) |  |
| Unknown | 0 | 3 |  |
| **Hemoglobin, g/L** |  |  | 0.101 |
| Median (Q1, Q3) | 123.0 (111.0, 138.0) | 118.0 (102.0, 135.0) |  |
| Unknown | 0 | 2 |  |
| **ALP, U/L** |  |  | 0.011 |
| Median (Q1, Q3) | 132.0 (82.0, 273.0) | 189.0 (121.0, 378.0) |  |
| Unknown | 3 | 1 |  |
| **ALT, U/L** |  |  | 0.009 |
| Median (Q1, Q3) | 56.0 (21.0, 157.0) | 99.0 (47.5, 220.5) |  |
| Unknown | 0 | 1 |  |
| **AST, U/L** |  |  | 0.031 |
| Median (Q1, Q3) | 40.0 (25.0, 82.0) | 54.5 (33.5, 104.0) |  |
| Unknown | 2 | 1 |  |
| **Creatinine, µmol/L** |  |  | 0.006 |
| Median (Q1, Q3) | 95.0 (74.0, 117.0) | 82.0 (67.5, 101.5) |  |
| Unknown | 0 | 1 |  |
| **Indication for transplant** |  |  | 0.007 |
| Alcohol | 12 (9.7%) | 17 (19.3%) |  |
| Autoimmune | 32 (25.8%) | 17 (19.3%) |  |
| HCC | 19 (15.3%) | 19 (21.6%) |  |
| MASH | 22 (17.7%) | 22 (25.0%) |  |
| Other | 20 (16.1%) | 11 (12.5%) |  |
| Viral | 19 (15.3%) | 2 (2.3%) |  |
| Cryptogenic | 1 | 1 |  |
| **Immunosuppression regimen** |  |  | 0.016 |
| Calcineurin inhibitor (CNI)-based | 104 (83.2%) | 84 (95.5%) |  |
| MTOR inhibitor | 5 (4.0%) | 0 (0.0%) |  |
| CNI + mTOR | 16 (12.8%) | 4 (4.5%) |  |
| None | 0 (0.0%) | 0 (0.0%) |  |
| Unknown | 0 | 1 |  |
| **Time from transplant to sampling, days** |  |  | 0.647 |
| Median (Q1, Q3) | 767.0 (184.0, 1952.0) | 665.0 (379.0, 1734.0) |  |
| Unknown | 0 | 2 |  |

<sup>1</sup> Continuous variables presented as median (Q1, Q3). Categorical variables presented as n (%)
<sup>2</sup>Continuous variables were compared using the Wilcoxon rank-sum test. Categorical variables were compared using Pearson's chi-square test with simulated p values based on 10,000 replicates.
**Abbreviations:** ALP = Alkaline Phosphatase; ALT = Alanine Aminotransferase; AST = Aspartate Aminotransferase; BMI = Body Mass Index; CNI = Calcineurin Inhibitor; mTOR = mechanistic Target of Rapamycin inhibitor; Tx = Transplant; MASH = Metabolic dysfunction-associated steatohepatitis; HCC = Hepatocellular Carcinoma; TCMR = T-cell mediated rejection; CTRL-LT = Control Liver Transplant; MASH-LT = MASH post-transplant
**Statistical tests:** Wilcoxon rank-sum test for continuous variables; Pearson’s chi-square test with Monte Carlo–simulated p-values (10,000 replicates) for categorical variables. \* P-value <0.05 (Significant)

### Genome-wide cfDNA methylation reveals a structured differential signal across graft injury phenotypes

Exploratory analysis of 5,391,008 genome-wide windows identified the strongest differential methylation between TCMR and CTRL-LT, with 13,587 regions significant at q<0.05. These regions were predominantly hypermethylated in TCMR and located within intronic and intergenic regions, with fewer promoter-proximal changes. Differences involving MASH-LT were smaller: 4,526 regions for MASH-LT versus CTRL-LT and 6,740 for MASH-LT versus TCMR met the stringent threshold of P≤0.001, but did not meet the genome-wide FDR threshold after multiple-testing correction. Detailed results and exploratory pathway analyses are provided in the **Supplementary Results** and **Supplementary Figures 1-3**.

### Feature selection and discovery-phase model development

Given the high dimensionality of genome-wide cfDNA methylation data, we performed feature selection to identify informative methylation regions. To enable computationally efficient selection, we partitioned the training dataset into overlapping 5,000-window blocks with 1,000-window overlaps. Boruta was applied within each block by comparing observed feature importance with randomized shadow features. We pooled candidates and subjected them to a final Boruta consolidation step, yielding 201 methylation windows.

Principal component analysis (PCA) of the complete feature set showed substantial overlap among TCMR, MASH-LT, and CTRL-LT, with the first two components explaining 26.0% of the variance. In contrast, the 201 selected windows showed clearer class separation, with the first two components explaining 44.7% of the variance **(Figure 2A–B)**.

**Figure 2.**
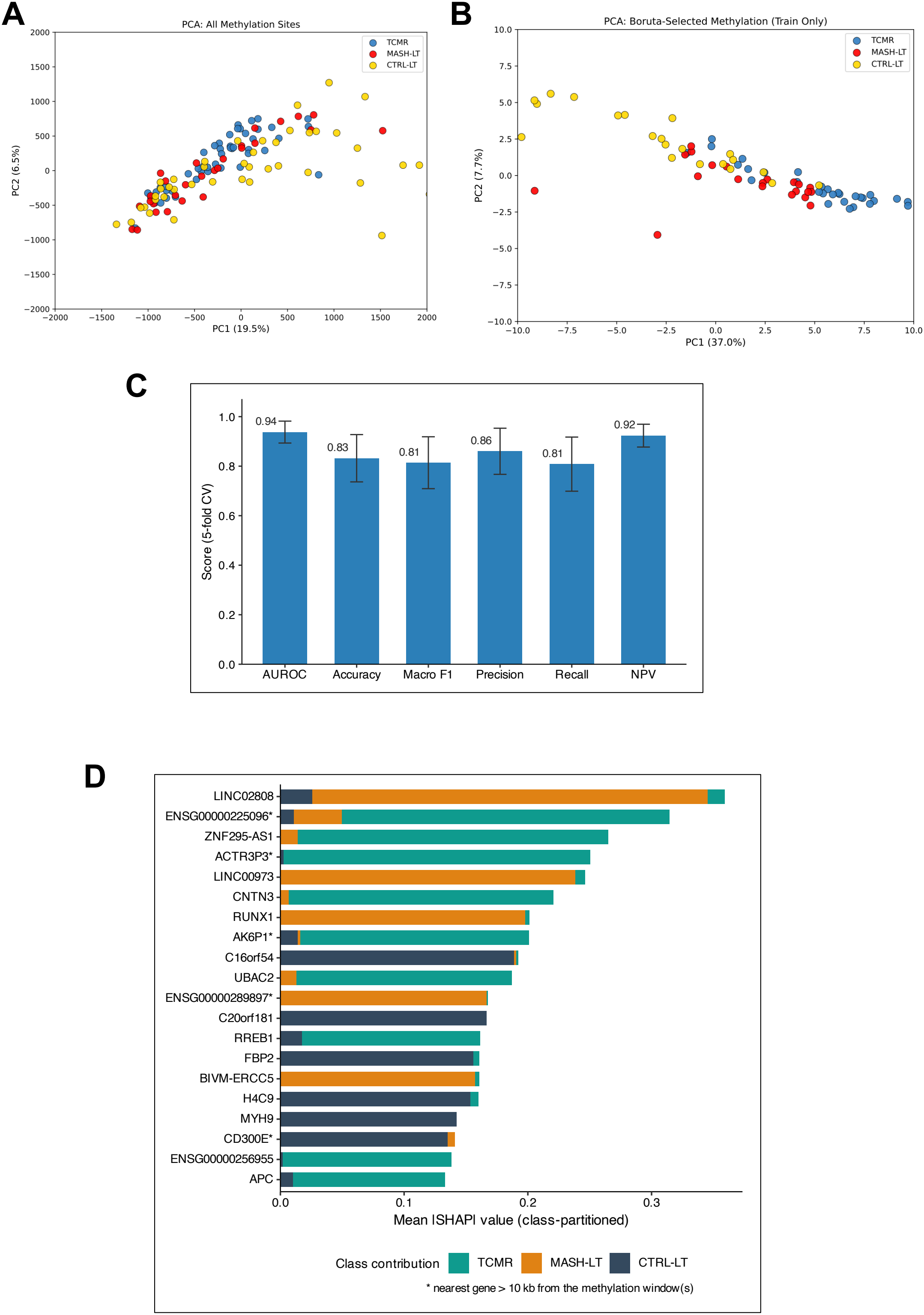
Discovery-phase feature space, cross-validated performance, and model interpretability. (A) Principal component analysis (PCA) of all genome-wide 300-bp methylation windows, with each point representing a patient coloured by graft pathology (CTRL-LT, MASH-LT, or TCMR). PC1 and PC2 explain 19.5% and 6.5% of variance, respectively (26.0% combined), and the classes substantially overlap. (B) PCA of the 201 Boruta-selected methylation windows in the training partition. PC1 and PC2 explain 37.0% and 7.7% of variance, respectively (44.7% combined), with clearer class separation. (C) Five-fold cross-validated performance of the methylation-only XGBoost discovery classifier: AUROC 0.94, accuracy 0.83, macro-F1 0.81, precision 0.86, recall 0.81, and negative predictive value (NPV) 0.92; error bars denote 95% confidence intervals. (D) TreeSHAP attribution for the methylation-only XGBoost model. The 20 displayed features are ranked by mean absolute SHAP value, and each bar is partitioned by contribution to the TCMR, MASH-LT, and CTRL-LT class scores. Asterisks mark windows whose nearest gene is more than 10 kb away.

### Discovery-phase classifier selection

Across five-fold cross-validation, Boruta selected a mean of 238 methylation windows per fold (range, 210–262). All six classifiers showed strong discrimination, with weighted AUROCs ranging from 0.90 to 0.96 **(Supplementary Figure 4)**. Although random forest achieved the highest mean AUROC (0.96; 95% CI, 0.92-0.99), confidence intervals overlapped across algorithms, and no model was statistically superior. We selected XGBoost as the primary classifier based on its overall balance of discrimination and classification performance.

XGBoost achieved a weighted AUROC of 0.94 (95% CI, 0.89-0.98), accuracy of 0.83 (95% CI, 0.77-0.90), macro-F1 score of 0.81 (95% CI, 0.74-0.89), sensitivity of 0.81 (95% CI, 0.72-0.89), positive predictive value of 0.86 (95% CI, 0.81-0.92), and negative predictive value of 0.92 (95% CI, 0.89-0.95; **Figure 2C**). We then used the same algorithm for targeted-panel evaluation.

### Feature-level interpretability

Features that influenced the model’s decisions were distributed predominantly across regulatory and non-coding regions rather than promoter loci **(Figure 2D)**, consistent with the broad cell-state and lineage information captured by cfDNA methylation. Genes such as RUNX1 and RREB1 have been linked to immune differentiation or fibrogenic signalling.^27–30^

### Tissue-of-origin signals across graft phenotypes

Non-negative matrix factorization (NMF)-based deconvolution identified immune and hepatocyte cfDNA components that differed across graft pathologies **(Figures 3A, B, E, F)**. Component 20 was enriched for monocyte/macrophage- and T-cell-specific unmethylated regions, whereas Components 11 and 19 showed both immune and hepatocyte enrichment **(Supplementary Figure 5)**.

**Figure 3.**
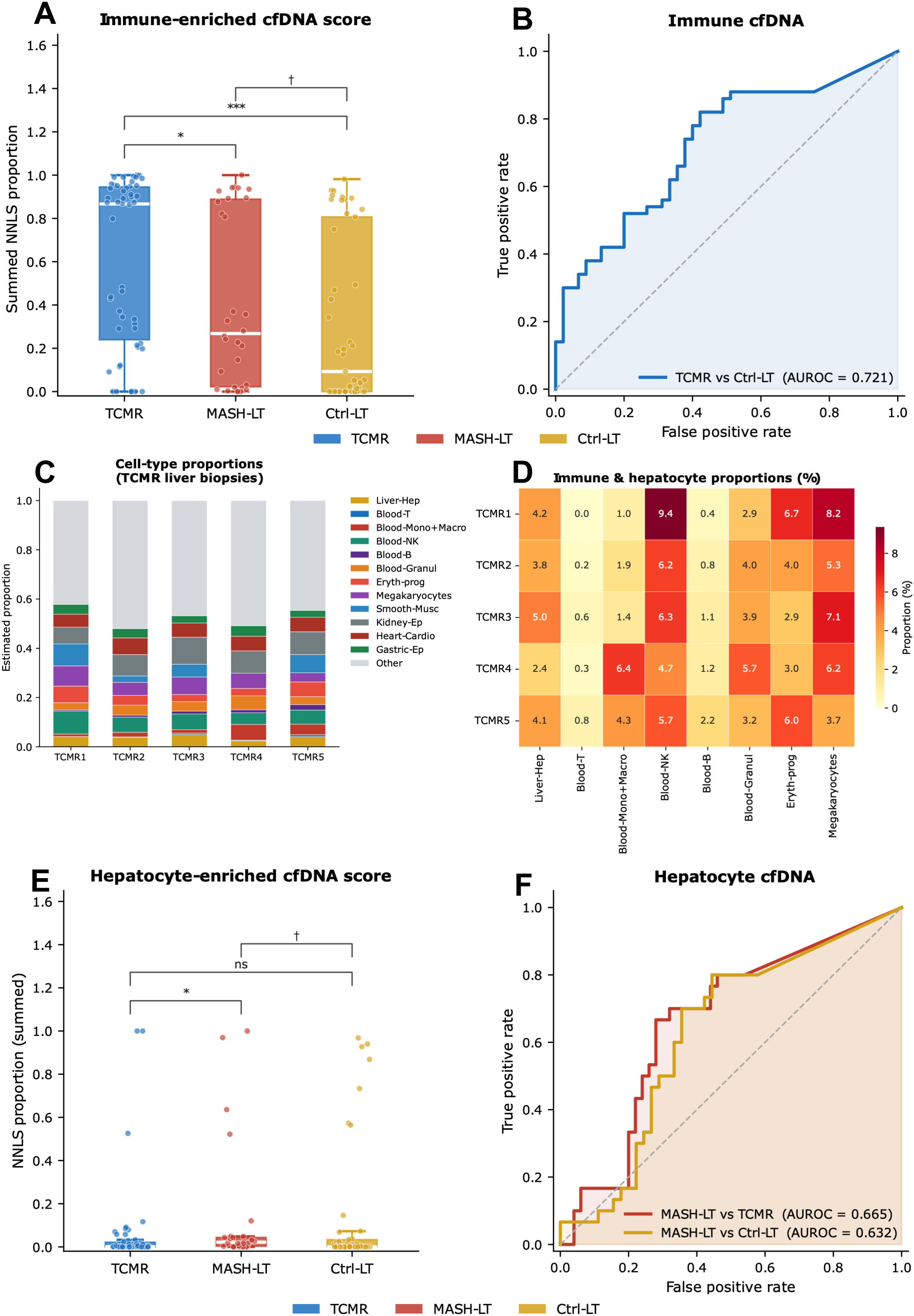
Tissue-of-origin deconvolution of plasma cfDNA methylation and independent tissue-level validation. (A) Immune-enriched cfDNA score by graft phenotype, highest in TCMR, consistent with immune-cell infiltration during rejection. (B) ROC curve for the immune-enriched score distinguishing TCMR from CTRL-LT (AUROC = 0.721). (C, D) Independent tissue-level validation by fragment-level cell-type deconvolution of whole-genome EM-seq profiles from five TCMR liver biopsies (TCMR1-5). (C) Estimated cell-type proportions per biopsy. Despite sample-level heterogeneity, the analysis revealed a consistent immune-enriched signature across TCMR biopsies, with a prominent NK-cell-associated component. The relatively low T-cell-assigned fraction may reflect overlap among immune methylation reference signatures or incomplete capture of disease-associated T-cell states by the deconvolution panel. (D) Heat map of immune- and hepatocyte-associated cell-type proportions (%) per biopsy, showing immune-cell (T-cell, monocyte/macrophage, NK) representation in the rejecting graft. (E) Hepatocyte-enriched cfDNA score by graft phenotype, elevated in MASH-LT. (F) ROC curves for the hepatocyte-enriched score distinguishing MASH-LT from TCMR (AUROC = 0.665) and MASH-LT from CTRL-LT (AUROC = 0.632). In (A) and (E), pairwise comparisons used two-sided Mann-Whitney U tests with Benjamini-Hochberg FDR correction (†q < 0.10, *q < 0.05, ***q < 0.001; ns, not significant). Blood-T, T cells; Blood-Mono+Macro, monocytes/macrophages; Blood-NK, natural killer cells; Blood-B, B cells; Blood-Granul, granulocytes; Eryth-prog, erythroid progenitors; Liver-Hep, hepatocytes.

The immune-enriched score was higher in TCMR than CTRL-LT (AUROC=0.721, q=0.00021) and MASH-LT (AUROC=0.637, q=0.041). A weaker difference was observed between MASH-LT and CTRL-LT (AUROC=0.618, q=0.085). Conversely, the hepatocyte-enriched score was higher in MASH-LT than TCMR (AUROC=0.665, q=0.041), with a weaker difference between MASH-LT and CTRL-LT (AUROC=0.632, q=0.085) and no difference between TCMR and CTRL-LT (AUROC=0.475, q=0.668).

Fragment-level deconvolution of whole-genome EM-seq data from five TCMR biopsies provided tissue-level support for the immune signal **(Figures 3C, D)**. Matched plasma and liver-tissue methylation profiles also showed moderate concordance (Pearson’s r = 0.56–0.71; **Supplementary Figure 6**). NK cells (4.7-9.4%) and monocytes/macrophages (1.0-6.4%) were the dominant identifiable immune fractions, whereas the assigned T-cell fraction was limited (0-0.8%), potentially reflecting limitations of bulk-tissue deconvolution and reference overlap. Hepatocyte-assigned fractions ranged from 2.4% to 5.0%. In contrast, NMF component 20 captured a broader immune signal, with the strongest enrichment for unmethylated regions associated with Blood-Mono Macro (monocytes/macrophages) and Blood-T (T cells). This pattern likely reflects a composite immune infiltrate rather than a single cell type and is consistent with the mixed NK-cell, monocyte/macrophage, and T-cell infiltration characteristic of TCMR.

### Targeted assay validation of a nine-locus cfDNA methylation panel

Of 91 cases selected for targeted-assay validation, two were excluded because of insufficient sequencing coverage, leaving 89 biopsy-confirmed cases (55 TCMR and 34 MASH-LT). Seven of the nine amplicons showed higher methylation in TCMR than MASH-LT, concordant with the immune-associated signal observed in the genome-wide analysis. In per-amplicon Mann-Whitney U tests, three amplicons, one on chromosome 14 and two on chromosome 17, were nominally significant (P < 0.05) **(Figure 4A)**. The directional concordance across seven amplicons supports successful translation of the genome-wide signal to the targeted assay.

**Figure 4.**
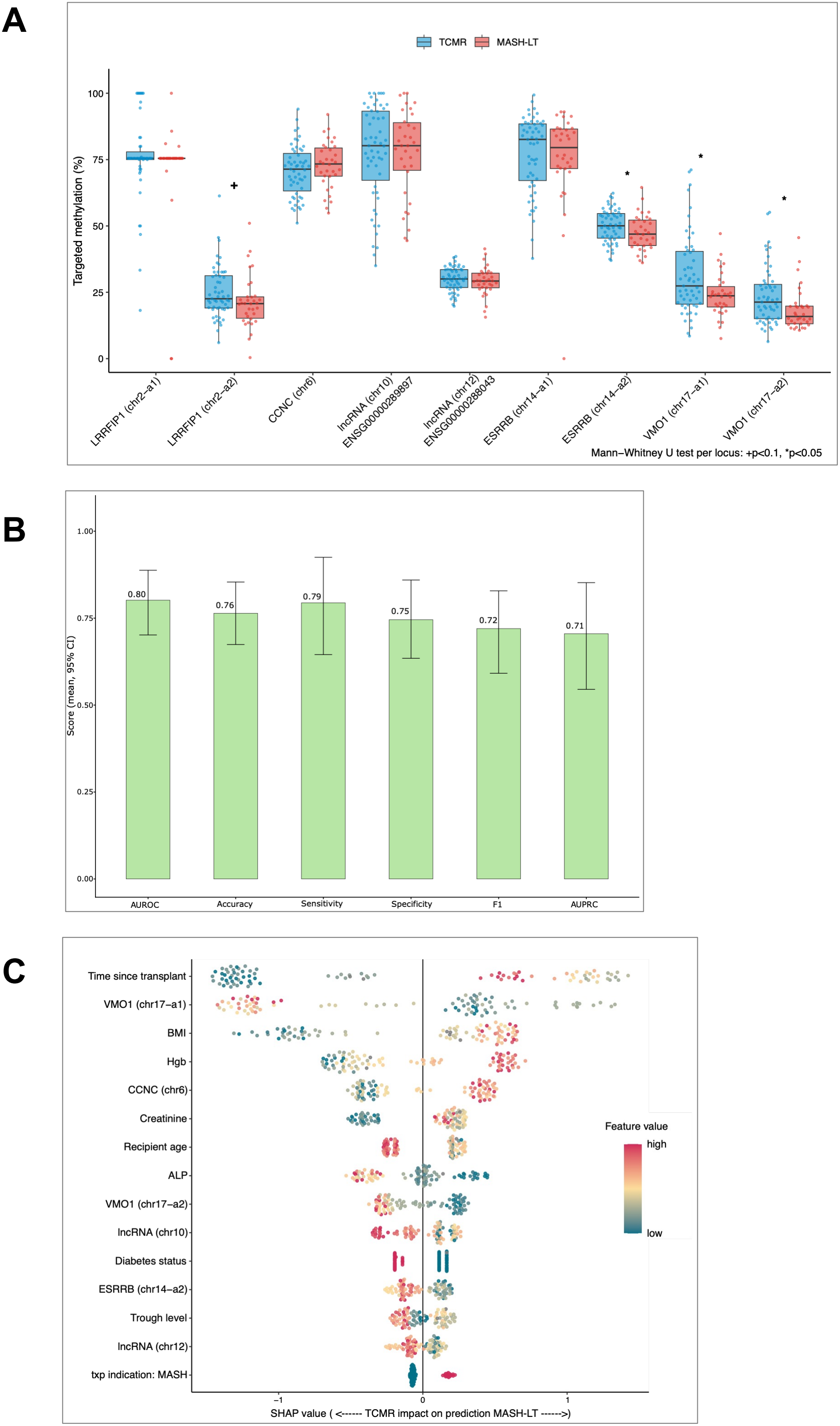
Validation of the targeted nine-locus cfDNA methylation panel (TCMR vs MASH-LT). A multimodal XGBoost classifier integrating the nine targeted methylation loci with routinely available clinical variables was evaluated in the independent targeted-panel cohort (n = 89) using five-fold cross-validation. (A) Targeted methylation (%) per amplicon by graft phenotype. Amplicons are labelled by nearest gene *(LRRFIP1, CCNC, ESRRB, VMO1)* or as lncRNA loci (chr10, chr12). Seven of nine amplicons showed higher mean methylation in TCMR; per-locus Mann-Whitney U tests are annotated (+p<0.1, *p<0.05). (B) Discrimination and classification metrics for the multimodal model (mean with 95% confidence intervals): AUROC 0.80, accuracy 0.76, sensitivity 0.79, specificity 0.75, F1 0.72, and AUPRC 0.71. (C) SHAP summary for the multimodal model, showing the 15 features with the largest mean absolute SHAP values; each point represents one patient, positioned by its SHAP value (impact towards MASH-LT to the right, TCMR to the left) and coloured by that feature’s value (low to high). Clinical variables (time since transplant, BMI, hemoglobin, creatinine) and several methylation loci (VMO1, CCNC, ESRRB) contributed most.

### Temporal and sample-storage effects on targeted-locus methylation

We next evaluated whether locus-level methylation was associated with time since transplantation or sample-storage duration. In the overall analysis, methylation at chr14_amp2 (ρ = -0.31, FDR = 0.02) and chr17_amp2 (ρ = -0.37, FDR = 0.003) decreased with increasing time since transplantation. However, neither association remained significant after stratification by diagnosis or after adjustment for diagnosis. Sample-storage duration was not associated with methylation at any locus after correction for multiple testing (**Supplementary Figures 8 and 9**).

### Targeted-panel multimodal classification of TCMR and MASH-LT

An XGBoost classifier integrated the nine-locus methylation panel with routinely available clinical and laboratory variables, including tacrolimus trough level and time since transplantation. Inputs were selected to reflect information available at the point of care and support the clinician-facing reporting workflow.

The multimodal model achieved an AUROC of 0.80 (95% CI, 0.70-0.89), accuracy of 0.76, sensitivity of 0.79, specificity of 0.75, F1 score of 0.72, and AUPRC of 0.71 **(Figure 4B)**. Six of the nine methylation loci were represented among the 15 highest-ranked features in the global SHAP analysis, indicating that molecular features contributed to model predictions **(Figure 4C)**. These findings indicate that the distilled nine-locus panel retains diagnostic information for distinguishing TCMR from MASH-LT at a scale compatible with a minimally invasive assay.

### Clinician-in-the-loop multi-agent reporting framework

The workflow generated reports for all 89 targeted-panel cases by sequentially processing model outputs and clinical context through seven specialized agents **(Figure 5A)**. The DiagnosisAgent presented the model prediction and feature attributions; the ReasoningAgent summarized supporting and opposing evidence; and the CoherenceAgent evaluated agreement between the molecular prediction and biochemical phenotype, flagging possible competing injury patterns. The SOPAgent applied protocol-based tacrolimus logic, the NotePatternAgent retrieved management patterns from similar de-identified notes, the SafetyAgent enforced guardrails and missing-data warnings, and the ReportAgent assembled the final clinician-facing summary. All agents operated over a shared patient state.

**Figure 5.**
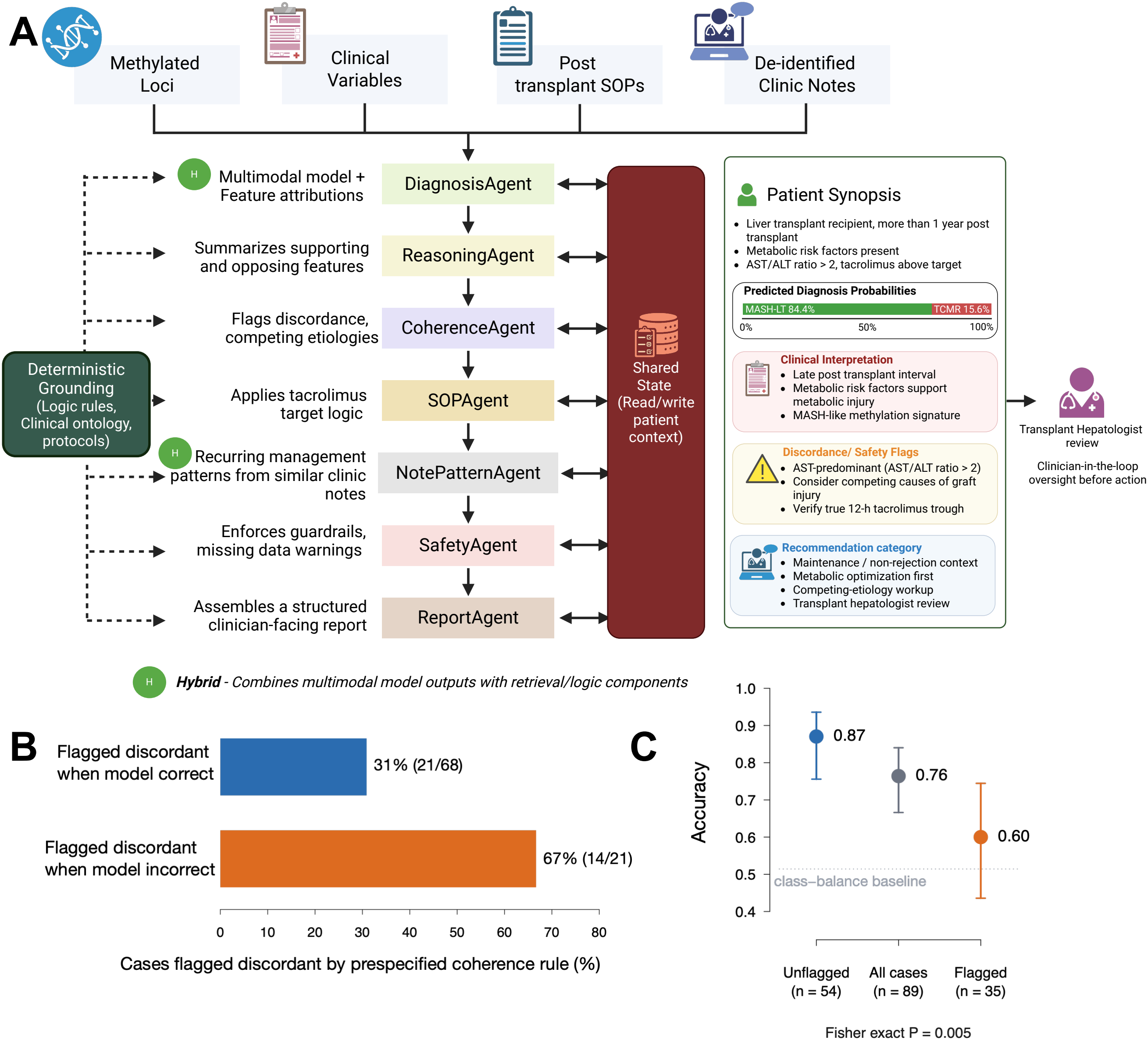
Clinician-in-the-loop multi-agent reporting workflow and its behaviour across the targeted-panel cohort. (A) Workflow architecture. A sequential system of seven language-model agents converted model outputs into a structured, clinician-facing report using a shared patient-context state. Inputs comprised the multimodal model’s predicted probabilities and SHAP feature attributions, UHN post-transplant standard operating procedures (SOPs), and de-identified clinic notes. The agents ran in a fixed order: DiagnosisAgent (integrates the model prediction with feature attributions), ReasoningAgent (summarizes supporting and opposing features), CoherenceAgent (flags biochemical discordance and mixed etiologies), SOPAgent (applies immunosuppression and tacrolimus target logic), NotePatternAgent (retrieves recurring management patterns from similar clinic notes), SafetyAgent (enforces guardrails and issues missing-data warnings), and ReportAgent (assembles the structured report). Every agent paired a deterministic component that computed values with a language model that reasoned over them; the computed values were then reimposed and could not be overridden. The “H” indicates the two agents that additionally integrated an external component, namely the multimodal model output (DiagnosisAgent) and note retrieval (NotePatternAgent). All outputs required transplant hepatologist review before any clinical action (clinician-in-the-loop); the right panel shows an example synthesized patient synopsis. (B) The agent layer concentrated biochemical-discordance flags on the model’s errors. The biochemical-discordance flag was present in 14 of 21 patients whose classification was incorrect (67%), compared with 21 of 68 correctly classified patients (31%); risk ratio 2.16 (95% CI, 1.35-3.44), P = 0.005 by Fisher’s exact test. Because the flag was generated without access to the histological diagnosis, this concentration indicates that the workflow preferentially marked cases the model was likely to misclassify for clinician review. (C) Accuracy among predictions without a discordance flag, all predictions, and predictions with a discordance flag. Error bars indicate 95% confidence intervals; the dotted line shows the majority-class accuracy baseline within the flagged subgroup.

The deterministic biochemical-coherence rule flagged 14 of 21 incorrect predictions (67%), compared with 21 of 68 correct predictions (31%; risk ratio, 2.16; 95% CI, 1.35-3.44; P=0.005; **Figure 5B**). Of the 14 TCMR cases misclassified as MASH-LT, 12 were flagged by the biochemical-coherence rule for closer clinical review. Because the rule had no access to histology, this enrichment reflected molecular-biochemical discordance rather than knowledge of the reference diagnosis. Accuracy was 0.87 among unflagged predictions (47/54), compared with 0.76 overall and 0.60 among flagged predictions (21/35; P=0.005; **Figure 5C**). The flag enriched for classification errors while appropriately remaining advisory: 21 of 35 flagged predictions were correct and therefore still required contextual clinician assessment. Consistent with the safety-oriented design of this proof-of-concept framework, 57 of 89 reports met at least one criterion for mandatory clinician review.

Probability-based triage at matched coverage achieved an accuracy of 0.83 and overlapped with the biochemical rule in only 20 of 35 cases, indicating that clinical discordance captured information distinct from model confidence. Methylation features contributed a median of 35.6% of total absolute SHAP attribution and ranked among the five most influential features in 87 of 89 reports **(Supplementary Figure 7)**.

A representative clinician-facing report is shown in **Figure 6**. For predicted TCMR cases, reports highlighted findings consistent with immune-mediated graft injury and flagged the need for clinician review of immunosuppression adequacy and, where appropriate, biopsy confirmation. For predicted MASH-LT cases, reports emphasized patterns of metabolic graft injury, cardiometabolic risk modification, and caution against unnecessary immunosuppression escalation. In cases of renal dysfunction, the framework flagged calcineurin inhibitor nephrotoxicity as a relevant safety consideration. In patients transplanted for hepatocellular carcinoma, mTOR-based strategies were presented as considerations for clinician review where appropriate.

**Figure 6.**
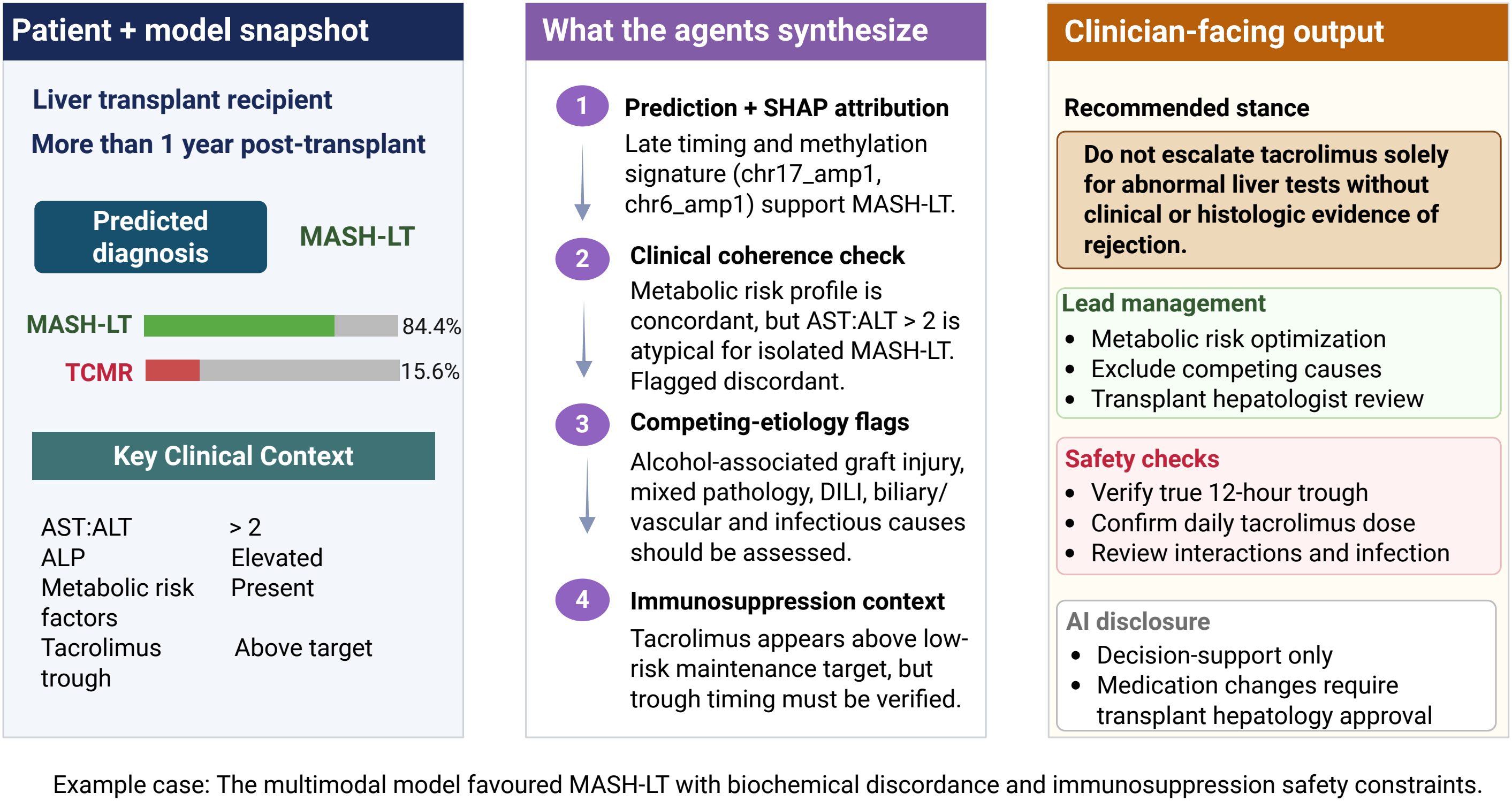
Representative clinician-facing output from the multi-agent framework. The left panel summarizes a de-identified liver transplant recipient, for whom the multimodal model predicted MASH-LT with 84.4% probability (TCMR, 15.6%). The biopsy-confirmed diagnosis was MASH-LT, so the prediction was correct; the case was nonetheless flagged by the coherence rule on an AST-predominant pattern (AST:ALT > 2), illustrating that a flag denotes a prediction that should not be acted on without further evaluation rather than one that is necessarily wrong. The middle panel shows the structured synthesis of model attribution, clinical-coherence assessment, competing-etiology flags, and immunosuppression context. The right panel presents the advisory clinician-facing output: a recommended stance, management considerations, safety checks, and an explicit statement that medication changes require transplant-hepatology approval. This example illustrates decision support only and does not constitute an autonomous treatment recommendation.

### Comparison of reporting architectures

Diagnostic agreement was the same (0.76) for all three approaches: multi-agent, single-agent and rule-based approaches, as they used the multimodal model predictions. Clinical-rule consistency was 1.00 for all approaches. Protocol accuracy was 0.99 for the multi-agent workflow and 1.000 for the single-agent and rule-based approaches.

The multi-agent workflow had higher internal consistency than the single-agent approach (0.99 vs 0.94; difference, 0.05; 95% CI, 0.02-0.07), as well as higher safety compliance (1.00 vs 0.94; difference, 0.06; 95% CI, 0.04-0.08) and completeness (1.00 vs 0.75; difference, 0.25; 95% CI, 0.197-0.30). Grounding was slightly higher with the single-agent approach (0.997 vs 0.986; difference, 0.011; 95% CI, -0.003 to 0.025). The rule-based approach scored 1.00 for protocol accuracy, clinical-rule consistency, grounding, safety compliance, and completeness. Its lower internal consistency score (0.50) reflected the absence of a separate reasoning narrative (**Supplementary Figures 10A-B**).

Across the 60 LLM-judge evaluations, the single-agent report was preferred 49 times, the multi-agent report eight times, and neither report three times. When the two presentation orders were considered together, preference remained consistent for the single-agent report in 20 of 30 cases and for the multi-agent report in one case; preference changed with report order in nine cases (**Supplementary Figures 10C**). The single-agent reports had fewer statements classified as unsupported (mean, 8.50 vs 10.15) and fewer internal contradictions (0.25 vs 0.58). They also received higher scores for actionable completeness (4.48 vs 4.02), expression of uncertainty (4.88 vs 4.35), and reasoning quality (3.90 vs 3.27) (**Supplementary Figures 10D**). The judge did not, however, receive all the inputs, such as the model predictions, SHAP, protocol, and intermediate workflow outputs used to generate the reports. Some workflow-derived information may therefore have been classified as unsupported.

After a targeted localized update, the revised conclusion was incorporated into 24 of 30 multi-agent reports and 26 of 29 single-agent reports, giving correction-uptake rates of 0.800 and 0.897, respectively. One single-agent report could not be evaluated because report generation failed. The multi-agent workflow resulted in less overall change to the report (mean text-change score, 0.72 vs 0.96) and took less time to generate the revision (23.6 vs 59.3 seconds). Thus, although the correction was incorporated less consistently, the modular workflow allowed a more localized and faster revision (**Supplementary Figures 10E**).

In the ablation analysis, removing the reasoning component had the largest effect, reducing internal consistency from 0.98 to 0.50. Removing the coherence, clinical-note, or safety narrative components produced smaller reductions. Removing the protocol narrative had little effect because the underlying deterministic protocol controls remained active. Safety compliance and completeness remained at 1.00 in all ablation experiments (**Supplementary Figures 10F**).

Both approaches handled the missing-input scenarios similarly. Missing information was identified, safety requirements were preserved, and a report was produced in all 18 evaluations for each approach. A withheld value appeared in one report from each approach.

## Discussion

This study addresses a clinically consequential distinction that conventional injury markers do not resolve: TCMR and MASH-LT can produce overlapping biochemical abnormalities but require opposing therapeutic strategies. Donor-derived cfDNA assays can sensitively identify graft injury but provide limited information about cause.^11,31^ In a prospective multicentre liver-transplant cohort, graft-derived cfDNA detected acute rejection with greater separation than routine liver tests. However, the etiology of injury remained incompletely resolved.^32^ By exploiting the cell-type and disease-state specificity of DNA methylation^12,13^, GraftScope extends cfDNA assessment from injury detection toward etiologic classification. Translation of the genome-wide signal into a nine-locus assay provides a scalable foundation for prospective clinical evaluation.

The intended use is diagnostic support at points of uncertainty rather than autonomous biopsy avoidance. An erroneous MASH-LT assignment could delay rejection treatment, while an erroneous TCMR assignment could expose a patient with metabolic injury to additional immunosuppression and its infectious, renal, and oncologic consequences, as well as worsened metabolic consequences.^1,3,10,33^ GraftScope could therefore complement existing assessment by helping clinicians prioritize repeat molecular testing, competing-cause evaluation, specialist review, or confirmatory biopsy.

Adding a multi-agentic AI clinical interpretation layer addresses a related translational challenge: placing a molecular classification in clinical context without allowing an automated prediction to bypass clinical judgment. Rather than generating or revising the diagnosis, the seven agents decomposed interpretation into complementary functions: summarizing supporting and opposing evidence, assessing molecular-clinical coherence, applying transplant-specific protocols, retrieving relevant documentation patterns, enforcing safety constraints, and assembling a clinician-facing report. The agents generated case-specific reasoning that made supporting evidence, contradictions, management context, and safety considerations explicit, while the deterministic coherence rule flagged predictions that needed closer review. This structured synthesis revealed uncertainty not captured by model probability alone.

Comparison with single-agent and rule-based reporting indicated that the main value of the multi-agent architecture was in report structure rather than diagnostic performance. It improved internal consistency, safety, and completeness and allowed faster, more localized updates, although update incorporation was less consistent. Removing the reasoning component had the greatest effect on internal consistency, highlighting its role in structured interpretation.

Previous multi-agent clinical systems have commonly used specialist discussion, adversarial review, or consensus to improve the diagnostic answer itself. In contrast, GraftScope holds the molecular prediction fixed and uses role specialization to structure interpretation and constrain downstream reporting. Because the multi-agent performance depends on design, GraftScope uses constrained role specialization and deterministic safeguards rather than unconstrained agent consensus.^34^

The biological analyses provide context for the observed etiologic signal. Immune-enriched cfDNA was highest in TCMR, whereas hepatocyte-enriched cfDNA was higher in MASH-LT than TCMR. These findings align with the principle that circulating methylation patterns retain information about their cellular origin and extend previous transplantation studies that identified hepatocyte and biliary injury after liver transplantation^17^ and tissue-injury signals in cardiac^18^ and kidney^19^ allograft rejection. Emerging molecular evidence further indicates that distinct liver-allograft rejection phenotypes, including TCMR, are characterized by identifiable immune signatures.^35^ Tissue-level analysis further supported a composite immune signal, although the deconvolution scores represent latent mixtures rather than individual cell populations.

Annotation of SHAP-ranked features showed that the signal was distributed across regulatory and non-coding regions rather than confined to promoter loci. Regions near RUNX1 and RREB1 may reflect pathways associated with immune differentiation and fibrogenic signalling^27–30^, although SHAP quantifies predictive contributions rather than causal mechanisms. Methylation features contributed substantially to individual targeted-model predictions and were more influential than most routinely available clinical variables. The nine-amplicon assay therefore translates the genome-wide discovery into a clinically scalable format suitable for analytical validation and prospective multicentre evaluation.

### Study Limitations

We evaluated the nine-locus panel in an international two-centre cohort and validated it in an independent cohort at UHN. Although we estimated performance using five-fold cross-validation, prospective multicentre evaluation studies are needed to assess transportability across centres, detect subclinical injury, and evaluate its utility in the broader differential diagnosis of graft injury. Methylation was not associated with sample storage duration. Further limitations include that samples for this study were retrieved from existing biorepositories with varying cryopreservation durations. Prospective studies are needed to confirm validity in freshly isolated samples.

The reporting workflows were evaluated retrospectively using automated checks and an LLM judge, without clinician review. Although the judge generally preferred the single-agent reports, it did not have access to the complete evidence used by the workflows, which may have led it to classify some information as unsupported. Blinded review by transplant clinicians using the complete supporting evidence is therefore needed to assess the clinical usefulness and safety of the reports.

In summary, plasma cfDNA methylation contains biologically coherent information that can help distinguish immune-mediated from metabolic liver-graft injury. GraftScope translates genome-wide discovery into a targeted assay coupled with a clinician-in-the-loop interpretation layer that identifies molecular-clinical discordance, and enables faster, more localized updates while preserving clinician oversight. This proof-of-concept study provides a foundation for cause-specific, clinically contextualized assessment of liver graft injury.

## Data Availability

The cfMeDIP-seq raw data (UHN cohort) are available with controlled access from EUROPEAN GENOME-PHENOME ARCHIVE (EGA) (https://ega-archive.org), accession EGAS00001007171 and EGAD50000001727.

## Acknowledgements

We thank Erin Winter, Peralta Peregrina and Sameera Rizvi for their assistance with sample collection, consent documentation, and the research ethics board protocol. We thank Maryam Naghibzadeh and Amirhossein Azhie for identifying eligible patients at UHN. We also thank Shenghui Su and Dr. Ana Konvalinka for providing prospectively collected plasma samples from the MOT Biobank, which were integral to this work. We thank Ilinca Lungu, Beatriz Lujan Toro, Prisni Rath, Lawrence Heisler, Bernard Lam, and Muhammad Enrizky Brillian for their technical assistance with cfMeDIP-seq and EM-seq, and Jawad Salehi, Chao Jie Zhen, and Julissa Tsao for their assistance with the QIAGEN assay and customized panel development.

## Declaration of generative AI and AI-assisted technologies in the writing process

During the preparation of this work, the author(s) used ChatGPT (OpenAI) and Claude (Anthropic) to assist with language editing and clarity of expression. After using these tools, the authors reviewed and edited the content as needed and take full responsibility for the content of the publication.

## Author contributions

Concept and design: M.B., S.G., C.B.; Patient data collection: E.P., B.E., bioinformatics and statistical data analysis: S.G, C.B.; Machine learning modelling and agentic framework: S.G.; Validation assay: E.P.; Dashboard preparation: C.S., S.G.; Literature search and data compiling: S.G., C.B.; Histology/pathology: S.F., B.H.; Writing of the article: S.G., C.B., M.B.; Editing and revision of the article: S.G., C.B., E.P., C.S., S.N., S.H., B.J.H, D.D.C., B.H., J.N.K., B.E., R.T., E.J., M.B.

## Abbreviations

AI: artificial intelligence
ALP: alkaline phosphatase
ALT: alanine aminotransferase
AST: aspartate aminotransferase
AUPRC: area under the precision-recall curve
AUROC: area under the receiver operating characteristic curve
BMI: body mass index
cfDNA: cell-free DNA
cfMeDIP-seq: cell-free methylated DNA immunoprecipitation sequencing
CI: confidence interval
CTRL-LT: controls post-transplant
EM-seq: enzymatic methyl sequencing
FDR: false-discovery rate
Hb: haemoglobin
LLM: large language model
LT: liver transplantation
MASH: metabolic dysfunction-associated steatohepatitis
MASH-LT: metabolic dysfunction-associated steatohepatitis post-transplant
NMF: non-negative matrix factorization
NNLS: non-negative least squares
PCA: principal component analysis
ROC: receiver operating characteristic
SHAP: Shapley additive explanations
SOP: standard operating procedure
TCMR: T-cell mediated rejection
UHN: University Health Network.

## References

1. European Association for the Study of the Liver et al. EASL Clinical Practice Guidelines on liver transplantation. Journal of Hepatology 81, 1040–1086 (2024).

2. Rabindranath, M. et al. A comprehensive review of liver allograft fibrosis and steatosis: from cause to diagnosis. Transplantation Direct 9, e1547 (2023).

3. Montano-Loza, A. J., Rodríguez-Perálvarez, M. L., Pageaux, G.-P., Sanchez-Fueyo, A. & Feng, S. Liver transplantation immunology: Immunosuppression, rejection, and immunomodulation. Journal of Hepatology 78, 1199–1215 (2023).

4. Saunders, E. A. et al. Outcome and safety of a surveillance biopsy guided personalized immunosuppression program after liver transplantation. American Journal of Transplantation 22, 519–531 (2022).

5. Loupy, A., Sablik, M., Khush, K. & Reese, P. P. Advancing patient monitoring, diagnostics, and treatment strategies for transplant precision medicine. The Lancet 406, 389–402 (2025).

6. Tejedor, M. & Berenguer, M. The Art of Immunosuppression. in Fundamentals of Transplant Hepatology (eds Saigal, S. & Jothimani, D.) 587–617 (Springer Nature Singapore, Singapore, 2026). doi:10.1007/978-981-95-2624-6_29.

7. Levitsky, J. et al. Acute Rejection Increases Risk of Graft Failure and Death in Recent Liver Transplant Recipients. Clinical Gastroenterology and Hepatology 15, 584–593.e2 (2017).

8. Mehtani, R. & Saigal, S. Long Term Complications of Immunosuppression Post Liver Transplant. Journal of Clinical and Experimental Hepatology 13, 1103–1115 (2023).

9. Rodríguez-Perálvarez, M., et al. Cumulative exposure to tacrolimus and incidence of cancer after liver transplantation. American Journal of Transplantation 22, 1671–1682 (2022).

10. Maddur, H., Wilson, N., Patil, P. & Asrani, S. Rejection in liver transplantation recipients. Journal of Clinical and Experimental Hepatology 14, 101363 (2024).

11. Levitsky, J. et al. Donor-derived cell-free DNA levels predict graft injury in liver transplant recipients. American Journal of Transplantation 22, 532–540 (2022).

12. Moss, J. et al. Comprehensive human cell-type methylation atlas reveals origins of circulating cell-free DNA in health and disease. Nature Communications 9, 5068 (2018).

13. Loyfer, N. et al. A DNA methylation atlas of normal human cell types. Nature 613, 355–364 (2023).

14. CCGA Consortium et al. Sensitive and specific multi-cancer detection and localization using methylation signatures in cell-free DNA. Annals of Oncology 31, 745–759 (2020).

15. Li, S. et al. Comprehensive tissue deconvolution of cell-free DNA by deep learning for disease diagnosis and monitoring. Proceedings of the National Academy of Sciences 120, e2305236120 (2023).

16. McNamara, M. E. et al. Circulating cell-free methylated DNA reveals tissue-specific, cellular damage from radiation treatment. JCI Insight 8, (2023).

17. McNamara, M. E. et al. Circulating cell-free DNA methylation patterns indicate cellular sources of allograft injury after liver transplant. Nature Communications 16, 5310 (2025).

18. Andargie, T. E. et al. Allograft and recipient tissue injury during cardiac allograft rejection: Evidence from cell-free DNA. American Journal of Transplantation 26, 1434–1446 (2026).

19. Spector, B. L. et al. Total plasma cfDNA methylation in pediatric kidney transplant recipients provides insight into acute allograft rejection pathophysiology. Clinical Immunology 275, 110475 (2025).

20. Demetris, A. et al. Banff Schema for Grading Liver Allograft Rejection: An International Consensus Document. Hepatology 25, 658–663 (1997).

21. Demetris, A. J. et al. 2016 Comprehensive Update of the Banff Working Group on Liver Allograft Pathology: Introduction of Antibody-Mediated Rejection. American Journal of Transplantation 16, 2816–2835 (2016).

22. Shen, S. Y., Burgener, J. M., Bratman, S. V. & De Carvalho, D. D. Preparation of cfMeDIP-seq libraries for methylome profiling of plasma cell-free DNA. Nature Protocols 14, 2749–2780 (2019).

23. Vaisvila, R. et al. Enzymatic methyl sequencing detects DNA methylation at single-base resolution from picograms of DNA. Genome research 31, 1280–1289 (2021).

24. Kursa, M. B. & Rudnicki, W. R. Feature Selection with the Boruta Package. J. Stat. Soft. 36, 1–13 (2010).

25. Lundberg, S. M. et al. From local explanations to global understanding with explainable AI for trees. Nature Machine Intelligence 2, 56–67 (2020).

26. Hong, S. et al. MetaGPT: Meta Programming for A Multi-Agent Collaborative Framework. in International Conference on Learning Representations (eds Kim, B. et al.) vol. 2024 23247–23275 (2024).

27. Ma, J., Wang, R., Fang, X. & Sun, Z. β-Catenin/TCF-1 Pathway in T Cell Development and Differentiation. Journal of Neuroimmune Pharmacology 7, 750–762 (2012).

28. Gattinoni, L. et al. Wnt signaling arrests effector T cell differentiation and generates CD8+ memory stem cells. Nature Medicine 15, 808–813 (2009).

29. Su, J. et al. TGF-β orchestrates fibrogenic and developmental EMTs via the RAS effector RREB1. Nature 577, 566–571 (2020).

30. Huang, J., Li, Y., Xu, D., Zhang, X. & Zhou, X. RUNX1 regulates SMAD1 by transcriptionally activating the expression of USP9X, regulating the activation of hepatic stellate cells and liver fibrosis. European Journal of Pharmacology 903, 174137 (2021).

31. Baumann, A. K. et al. Elevated fractional donor-derived cell-free DNA during subclinical graft injury after liver transplantation. Liver Transplantation 28, 1911–1919 (2022).

32. Schütz, E. et al. Graft-derived cell-free DNA, a noninvasive early rejection and graft damage marker in liver transplantation: A prospective, observational, multicenter cohort study. PLOS Medicine 14, e1002286 (2017).

33. Germani, G. et al. Management of recurrent and de novo NAFLD/NASH after liver transplantation. Transplantation 103, 57–67 (2019).

34. Ke, Y. et al. Mitigating cognitive biases in clinical decision-making through multi-agent conversations using large language models: simulation study. Journal of Medical Internet Research 26, e59439 (2024).

35. Engel, B. et al. Molecular signatures discriminating different types of rejection in human liver transplants. Journal of Hepatology 83, 1353–1363 (2025).

