## Supplementary Information for "GraftScope: Integrating Cell-Free DNA Methylation with Multi-Agent Clinical Reasoning for Diagnosis of Liver Graft Injury"

**Methods and Results**

**Plasma sample collection and processing.** Plasma samples associated with liver biopsies were stored at -80°C in the Multi-Organ Transplant Biobank at UHN or the MHH prospective liver biopsy biobank. Blood samples were collected in EDTA anticoagulant tubes and processed using a double-spin protocol: initial centrifugation at 1,600 × g for 10 minutes, followed by a second centrifugation at 16,000 × g for 10 minutes.

**Statistical analysis** was performed in R (v.4.4.3) (R core team, 2025) and GraphPad Prism (GraphPad Software, LLC) v.10.4.2. For categorical clinical variables in **Supplementary** **Tables 1-2**, the p-value was calculated with chi-squared (χ^2^) tests as appropriate, whereas for continuous variables the Wilcoxon rank-sum test or the Kruskal-Wallis test was applied.

**Methylation data pre-processing.** Genomic regions were defined as fixed 300-bp intervals and labeled in *chr:start-end* format. Raw fragment counts were converted to RPKM, features with ≥70% missingness or ≥70% zeros among non-missing values were removed, and values were log₂(x+ε) transformed. After splitting samples (70/30 hold-out and within each cross-validation fold), missing values were imputed using feature-wise median estimated on the training partition and applied to the held-out data to avoid leakage.

cfDNA methylation processing and analysis: Plasma cfDNA was profiled using cell-free methylated DNA immunoprecipitation sequencing (cfMeDIP-seq)^1^. cfDNA was extracted from frozen samples, libraries were prepared following the established protocol, and sequenced reads were aligned to the human genome (GRCh38) using BWA-MEM and converted to BAM format using SAMtools. Duplicates were removed, unique molecular identifiers (UMIs) were trimmed, and reads were sorted and indexed before analysis in R (v4.4.3). Methylation enrichment was computed with MEDIPS and MeDEStrand (**Supplementary Figure 1**). The read-count matrix was normalized, filtered, and converted to log2 counts per million (log2CPM) using edgeR.

**Correlation analysis.** We examined the relationship between common CpGs (n=859,686) in cfMeDIP-seq from plasma and Enzymatic Methyl-Seq (EM-seq)^2^ from liver tissue in a subgroup of five TCMR patients, for whom both molecular data types were available. Processing steps included: (i) calculating CpG counts per million (CPM) from EM-seq in 300-nucleotide windows to replicate the data format of cfMeDIP-seq; (ii) filtering both datasets for low signal (CPM < 10). Pearson’s correlation coefficient was used for the statistical analysis.

**Methylome profiling in matched liver samples*.*** Five frozen liver samples matched to plasma samples stored at -80°C were retrieved and processed using the EM-seq methodology. Raw data were pre-processed with msPIPE.^3^ Trimmed reads were checked for quality (FASTQC/MULTIQC), then aligned to the reference genome (GRCh38) with Bowtie, enabling methylation calling using Bismark.^4^ The CpG methylation profiles were used in the correlation analysis.

**Differential Methylation Analysis:** To identify methylation features that distinguish the Control, MASH-LT, and TCMR phenotypes, we performed differential methylation analysis on the training partition of the dataset. Samples were divided into training and test partitions using a stratified 70/30 split, stratified by phenotype group to preserve class proportions across partitions, and a fixed random seed to ensure reproducibility.

For each methylation region, we fitted an ordinary least squares (OLS) regression model using only training samples. Clinical covariates, such as age, sex, body mass index (BMI), and diabetes status, were used to account for potential confounding. Three pairwise contrasts were evaluated for each feature: MASH-LT vs CTRL-LT, TCMR vs CTRL-LT, and MASH-LT vs TCMR. For each contrast, a t-statistic was derived from the estimated contrast vector and the model covariance matrix, with the corresponding p-value computed against a t-distribution parameterized by the residual degrees of freedom. To control the false discovery rate across the large feature space, p-values for each contrast were adjusted using Storey's q-value method. A q-value threshold of 0.05 was applied to define statistical significance.

**Genomic Feature Annotation.** Each differentially methylated peak was annotated to the nearest gene from the hg38 reference genome. Peaks were classified into the following genomic regions: promoters, introns, and intergenic regions based on their distance to the nearest transcription start site (TSS).

**Pathway Enrichment Analysis.** Over-representation analysis was performed using the clusterProfiler R package to identify enriched biological pathways (KEGG and Reactome) and gene ontology (GO) terms among methylated genes. Analyses were conducted separately for each genomic region subset (all DMRs, intronic, and promoter) and for the direction of methylated change (hypermethylated, hypomethylated, and combined). The background gene universe was defined as the set of all unique genes annotated to the peaks across the genome. Enrichment p-values were adjusted for multiple testing using the Benjamini-Hochberg (BH) false discovery rate method. Terms were considered significantly enriched at an adjusted p-value (p.adjust) < 0.05. A gene list needed to contain at least 5 genes to qualify for enrichment analyses.

**Multimodal Machine Learning Diagnostic Tool: Feature Selection and Model Development**

Feature Selection

The dataset was split into training (70%) and test (30%) sets using stratified random sampling to preserve class proportions. The test set was withheld from all training, hyperparameter optimization, and calibration. Given the high dimensionality of the cfDNA methylation data, dimensionality reduction was performed on the genome-wide methylation data prior to model training using the Boruta algorithm, which identifies informative features by iteratively comparing real feature importances with those of randomized shadow features. Features were evaluated in overlapping 5,000-window chunks (1,000-window overlap). Chunk-level survivors were then subjected to a consolidating Boruta pass on the training partition only, yielding a final signature of 201 informative methylation windows. When repeated within each cross-validation fold, Boruta selected 262, 210, 259, 228, and 230 windows in folds 1-5 (mean 238).

Model Development

Discovery model development compared six classifiers: XGBoost, random forest, elastic-net logistic regression, support vector machine, a supervised-contrastive model, and a single-branch neural network. Clinical-only, methylation-only, and combined feature configurations were each evaluated by five-fold stratified cross-validation with Boruta feature selection repeated independently within each fold. Discovery was based on the methylation-only configuration. The models were statistically comparable at this cohort size because their confidence intervals overlapped (Supplementary Figure 4). Random forest had the highest mean AUROC (0.96), while XGBoost had the highest mean accuracy (0.83), precision (0.86), and negative predictive value (0.92), with macro-F1 and recall of 0.81. XGBoost was therefore adopted for its balanced classification performance, regularized additive formulation, and interpretable class-specific feature attribution; the same algorithm was subsequently used in the targeted-validation phase.

The discovery model was a gradient-boosted decision-tree classifier (XGBoost) trained on the fold-specific Boruta-selected methylation windows, configured with 300 trees, maximum tree depth 4, learning rate 0.05, subsample fraction 0.8, and column subsample fraction 0.8. Class imbalance was addressed using balanced class weights computed from the training labels. Comparator models (random forest, elastic-net logistic regression, and a radial-basis support vector machine) used standard configurations with balanced class weights; feature imputation (median) and standardization were fit on the training partition of each fold and applied to the held-out fold.

Model interpretability was assessed using SHAP feature attributions computed with TreeSHAP on the methylation-only XGBoost model. Methylation windows were ranked by mean absolute SHAP value across the three diagnostic classes to identify the most discriminative loci.

Model performance was estimated by five-fold stratified cross-validation with Boruta feature selection repeated within each fold, reported as the primary estimate of generalization across all metrics (weighted AUROC, accuracy, macro-averaged F1, precision, recall, positive predictive value, and negative predictive value). The single 70/30 discovery split was used only for feature selection, SHAP interpretability, and derivation of the targeted panel, not for performance estimation.

Targeted-panel validation

The targeted-validation analysis included 89 biopsy-confirmed graft-injury cases (55 TCMR and 34 MASH-LT). A multimodal XGBoost model was constructed using 19 routinely available clinical variables combined with nine targeted methylation measurements. The model was evaluated using stratified five-fold cross-validation. Within each fold, missing continuous variables were median-imputed and standardized using parameters estimated from the training partition; class balancing and model fitting were also restricted to the training partition. Each patient therefore contributed one held-out probability to the pooled prediction set. AUROC and AUPRC were calculated from continuous probabilities, whereas accuracy, sensitivity, specificity, precision, and F1 score used a prespecified MASH-LT probability threshold of 0.50.

Methylation contribution to clinician-facing explanations. Across all 89 patients in the targeted-validation cohort, feature attribution was quantified using class-specific TreeSHAP values for the multimodal targeted-panel model. Attributions were captured within the cross-validation loop, so each patient’s contributions derive from the fold model that did not observe them and sum, with the model bias, to the logit of that patient’s probability (maximum deviation 2.4 × 10⁻⁶). Attributions taken from the model fitted on the full cohort would instead sum to an in-sample scoring and may point at a different class than the one reported. Because each fold standardizes on its own training partition, attribution magnitudes carry minor fold-to-fold variation when compared across patients. For each patient, methylation share was defined as the sum of absolute SHAP values for the nine targeted methylation features divided by the sum of absolute SHAP values across all model features. We also recorded the number of methylation loci among the five features with the largest absolute SHAP values. These analyses were descriptive and were not used for model fitting or selection.

Biochemical-coherence rule and selective-prediction analysis. The coherence decision is computed deterministically from the patient's liver biochemistry and the predicted class, without access to the histological diagnosis. Four prespecified criteria were evaluated: atypical biochemistry for a predicted MASH-LT case (marked injury, a cholestatic-leaning pattern, or AST:ALT above 2), significant but not marked injury with a predicted MASH-LT case, normal or near-normal liver tests with a predicted TCMR case, and an AST-predominant pattern. A case was flagged if any criterion fired. Thresholds were fixed in advance (ALT or AST above 80 U/L or ALP above 200 U/L for significant injury; above 200 U/L and 400 U/L respectively for marked injury; ALT 45 U/L, AST 40 U/L and ALP 140 U/L for normal). Per-criterion Fisher exact P values were 0.031, 0.305, 0.137 and 0.178 against a Bonferroni-corrected threshold of 0.0125, so the criteria are reported as one composite rule rather than four separately validated tests. Accuracy in flagged and unflagged subsets was compared by Fisher's exact test, with the difference between unflagged accuracy and accuracy across all cases estimated by 10,000 bootstrap resamples over patients. The comparator deferral rule withheld the same number of cases with the smallest out-of-fold probability margin. The comparison of accuracy between flagged and unflagged cases was exploratory; the rule and its thresholds were prespecified.

**Targeted panel development**

Candidate loci for the targeted assay were prioritized within the discovery cohort only, using the 201 Boruta-selected methylation windows as the candidate universe. Locus importance and stability were estimated by a repeated-holdout procedure: the discovery training partition was divided into 40 stratified 80/20 train-validation resamples, and within each resample four regularized linear classifiers, L2-, L1-, and elastic-net-penalized logistic regression and a linear support-vector machine, all class-weighted, were fit on the 80% slice, with median imputation and standardization fit on that slice only. For each of the resulting 160 model-by-resample runs, permutation importance and SHAP values were computed on the held-out 20%. Regularized linear models were used at this stage to obtain a stable, algorithm-agnostic ranking in the high-dimensional, small-sample setting; the classifier deployed and evaluated in the targeted-validation cohort was gradient-boosted trees (XGBoost).

Each locus was scored on three components: consensus importance (the mean of min–max-normalized permutation and SHAP importance), selection stability (the fraction of the 160 runs in which the locus ranked in the top 20% of features), and biological plausibility. Loci were prioritized by a single pre-specified composite score, final score = 0.50 × consensus importance + 0.40 × selection stability + 0.10 × biological plausibility. The biological-plausibility term was an additive bonus reflecting protein-coding status (+0.05), pathway relevance (+0.05), liver expression (+0.05), and promoter or intragenic localization (+0.05), with an additional +0.15 when the protein-coding, pathway, and tissue criteria were all met. Redundant loci were removed by greedy Spearman correlation pruning (|ρ| ≥ 0.90, retaining the highest-ranked locus per correlated group) after residualizing loci on the clinical covariates, yielding a nonredundant candidate pool of up to 80 loci; compact panels of 5–12 loci were then examined by sequential floating forward selection with five-fold cross-validation. The final assay comprised nine amplicons targeting six genomic regions, LRRFIP1, CCNC, ESRRB, VMO1, and two long non-coding RNA loci on chromosomes 10 and 12, selected to prioritize interpretable, assayable loci; across the repeated-holdout procedure these loci showed cross-split selection frequencies of 0.46–0.67 (discovery-cohort median 0.18). All ranking, correlation pruning, and panel selection were performed exclusively within the discovery cohort, with every preprocessing and importance step fit inside training splits; no targeted-validation samples were used at any stage of panel development.

**Tissue-of-origin deconvolution.** We performed tissue-of-origin (TOO) deconvolution of cfDNA methylation profiles using non-negative matrix factorization (NMF). A samples-by-features matrix X (125 samples × 5,391,008 CpG loci) was decomposed as X ≈ WH, where W (samples × K) contains per-sample component loadings and H (K × features) contains component signatures. We set K=24 components based on a formal rank selection analysis spanning K=8-34 using reconstruction error elbow, cophenetic correlation coefficient, and silhouette score across N=5 random restarts per K. While K=20 emerged as the statistically optimal rank (CCC=0.998, silhouette=0.685), K=24 was selected to balance factorization stability (CCC=0.979, silhouette=0.607) with biological resolution, as immune-enriched components critical for distinguishing rejection were not resolved at K=20. NMF was performed using a Kullback–Leibler divergence loss with multiplicative update solver and nndsvda initialization (maximum 2,000 iterations). Prior to factorization, features were column-sum normalized; negative values were clipped to zero, and missing or infinite values were replaced with zero. Row-wise L1-normalized W yielded estimates of proportions resembling a mixture. To obtain variance-reduced, initialization-insensitive estimates, we additionally performed non-negative least squares (NNLS) refit of each sample against the fixed signatures H; these NNLS-derived proportions were used in all downstream analyses.

To annotate each NMF component biologically, per-component signature peaks, ranked by NMF weight and restricted to the top K=2,000 sites, were intersected with the Loyfer human methylome atlas. Deconvolution was based on cell-type-specific unmethylated regions that show greater cell-type exclusivity and lower background signal across non-target tissues. All genomic coordinates were harmonized to hg38. Enrichment of each NMF component for each cell type was quantified using a one-sided hypergeometric test, with the deduplicated union of the top 2,000 sites across all components as the background universe. P-values were corrected for multiple testing across all components × cell-type pairs using the Benjamini–Hochberg procedure (FDR threshold α=0.10).

Per-sample cell-type scores were computed by summing NNLS-refit proportions of the top N=3 components most significantly enriched for each cell type, ranked by −log10 hypergeometric p-value. Group differences were evaluated with two-sided Mann-Whitney U tests, and discriminative performance was quantified by the AUROC. Multiple testing correction was applied per contrast using the Benjamini–Hochberg procedure (α=0.10).

**Tissue methylation deconvolution of TCMR liver biopsies.** To provide independent tissue-level validation of the cfDNA-derived signals, we also applied fragment-level deconvolution to whole-genome EM-seq profiles from five TCMR liver biopsies. We leveraged EM-seq's single-base resolution and strand-specific CpG coverage to enable per-fragment (unmethylated) U, (methylated) M, (mixture) X classification. BAM files were coordinate-sorted and indexed with SAMtools, then converted to PAT format with wgbstools. Fragment-level deconvolution was performed using UXM deconvolution against the Loyfer hg38 reference atlas, which encodes the fraction of unmethylated fragments per marker region across 39 human cell and tissue types. The fraction of U-reads per marker region per sample was then used as the observed signal. UXM applies a NNLS algorithm to estimate the relative contribution of each cell type to the observed methylation pattern, using 900 cell-type-specific marker regions as features; on average, 640 of 900 markers were covered per sample. Estimated cell-type proportions were normalized to sum to 1 per sample.

**DNA extraction**

Cell-free DNA (cfDNA) was isolated from 1.5 mL plasma samples using the QIAamp Circulating Nucleic Acid Kit (Qiagen, Hilden, Germany) according to the manufacturer's instructions. Purified cfDNA was subsequently used for downstream molecular analyses.

DNA from macrodissected formalin-fixed paraffin-embedded (FFPE) tissue specimens was extracted using the Mag-Bind® FFPE DNA/RNA 96 Kit (M6955-00, Omega Bio-tek, Norcross, GA, USA) on the KingFisher™ Flex Purification System (5400620, Thermo Fisher Scientific, Waltham, MA, USA), following the manufacturer's semi-automated magnetic bead-based protocol. Extracted DNA was quantified and stored until further analysis.

CfDNA for targeted bisulfite sequencing samples was isolated from 1.5 mL plasma using the QIAamp MinElute ccfDNA Midi Kit (Qiagen, Hilden, Germany) and the QIAcube automated extraction platform according to the manufacturer's instructions. Plasma samples were incubated with 45 µL Magnetic Bead Suspension, 82.5 µL Proteinase K, and 225 µL Bead Binding Buffer for 10 min at room temperature. Following magnetic-bead enrichment and purification on QIAamp UCP MinElute columns using the QIAcube workflow, cfDNA was eluted in 45 µL Ultra-clean Water and stored at −20°C until use.

**Targeted bisulfite sequencing**

Primers were designed using Qiagen's GeneGlobe Custom Panel Design service (<https://geneglobe.qiagen.com>). Genomic DNA was quantified before bisulfite conversion using the Qubit High Sensitivity DNA Assay (Thermo Fisher Scientific). Samples were processed using either 12 ng or 40 ng of genomic DNA, depending on availability. Bisulfite conversion was performed using the EpiTect Fast DNA Bisulfite Kit (Qiagen), and converted DNA was purified using the supplied cleanup columns. When required to reach the desired input, multiple conversion reactions were performed and the products pooled before library preparation. For low-input samples, carrier RNA was added during bisulfite cleanup according to the manufacturer's recommendations to maximize DNA recovery.

Libraries were prepared using the QIAseq Targeted DNA Methyl Panel (Qiagen, Hilden, Germany) according to the manufacturer's instructions without modification. Library amplification was performed using 24 PCR cycles for samples prepared from 12 ng genomic DNA input and 22 PCR cycles for samples prepared from 40 ng genomic DNA input, following the manufacturer's recommendations.

Final library size distributions were assessed using a Bioanalyzer (Agilent Technologies), and library concentrations were measured using the Qubit High Sensitivity DNA Assay (Thermo Fisher Scientific). Library molarity was calculated based on fragment size and DNA concentration, and libraries were normalized and pooled to a final concentration of 4 nM. The pooled libraries were denatured with an equal volume of 0.2 N NaOH for 5 minutes at room temperature, diluted to 20 pM using HT1 buffer (Illumina), and further diluted to a final loading concentration of 10 pM. A total of 600 μL of the denatured library pool was loaded onto an Illumina MiSeq reagent cartridge and sequenced on an Illumina MiSeq instrument with 40% PhiX control library (Illumina) and a custom QIAseq Read 1 primer (Qiagen, Hilden, Germany). Sequencing was performed at the Princess Margaret Genomics Centre (PMGC) on the Illumina Miseq using 151 cycles for Read 1, 151 cycles for Read 2, 8 cycles for Index 1, and 8 cycles for Index 2.

**Results**

**Methylation data analysis revealed unique patterns associated with specific graft pathologies.** Exploratory analysis revealed strong enrichment across all samples. In particular, the TCMR patients showed higher, statistically significant enrichment levels in read saturation and in CG, C, and G regions compared with the control group (**Supplementary** **Figure 1**).

**Distinct cfDNA Methylation Landscapes Characterize TCMR and MASH-LT**

Differential methylation analysis was conducted across three comparisons: TCMR vs CTRL-LT, MASH-LT vs CTRL-LT, and MASH-LT vs TCMR. For TCMR vs CTRL-LT, 13,587 DMRs were significant at q < 0.05: 8,761 intronic, 4,368 intergenic, and 458 promoter DMRs. No DMRs reached q < 0.05 in the two MASH-LT comparisons; therefore, these exploratory contrasts are reported at p <= 0.001. This threshold identified 4,526 DMRs for MASH-LT vs CTRL-LT and 6,740 for MASH-LT vs TCMR. The direction- and context-specific counts are shown in Supplementary Figure 2.

**Pathway enrichment of DMR-associated genes.** We tested whether genes near the DMRs were enriched for specific pathways **(Supplementary Figure 3)**. A set of cell-adhesion and cytoskeletal pathways was enriched across all three comparisons, such as focal adhesion, integrin signalling, adherens junctions, cell-adhesion-molecule (CAM) interactions, the RHO and RAC1 GTPase cycles, calcium signalling, platelet activation, and leukocyte transendothelial migration, fitting the tissue remodelling and immune-cell infiltration common to both types of graft injury. TCMR carried a clear immune signature, including chemokine and T-cell receptor signalling, CD28 co-stimulation, and IL-3/IL-5/GM-CSF signalling, together with Hippo, Wnt, Rap1, and cadherin signalling, extracellular matrix organisation, and the CDC42 GTPase cycle. MASH-LT instead showed metabolic and growth-signalling pathways, including PI3K-AKT signalling, intracellular second-messenger signalling, integration of energy metabolism, and cellular senescence. PI3K-AKT signals through mTOR, a central regulator of hepatic lipogenesis and the target of mTOR-inhibitor immunosuppression,^5^ so this enrichment most likely reflects mTOR-driven metabolic remodelling in the steatotic graft.

**Plasma cfDNA methylation is concordant with liver tissue methylation**.

Correlation analysis using methylated genes across all DMRs, both in plasma and tissue samples from a subset of five TCMR patients, revealed a significant association (*P* < 2.2e-15), with Pearson’s correlation coefficients ranging from R = 0.56 to 0.71 (**Supplementary Figure 6**). Although cfMeDIP-seq captures methylated fragment counts at 300-bp resolution rather than the single-base resolution of EM-seq, the correlation with tissue profiles indicates that circulating cfDNA methylation reflects graft-specific epigenetic changes, consistent with tissue–plasma methylation concordance reported across multiple cancer types. The moderate, rather than high, coefficient likely reflects dilution of graft-derived cfDNA by non-graft sources in the circulation, rather than a limitation of the methylation-based approach.

**Performance of the distilled nine-locus methylation panel**

The multimodal XGBoost model achieved an AUROC of 0.80 (95% CI, 0.70-0.89) and an AUPRC of 0.71. At the prespecified MASH-LT probability threshold of 0.50, accuracy was 0.76, sensitivity 0.79, specificity 0.75, and F1 score 0.72. Performance estimates derive from a single pooled out-of-fold prediction set across the 89 targeted-validation patients.

Methylation contribution to individual reports. Across all 89 patients of the targeted-validation cohort, methylation features contributed a median 35.6% of total absolute SHAP attribution (IQR, 30.8-41.2%). The median contribution was 35.7% (IQR, 31.2-41.2%) in biopsy-confirmed MASH-LT and 34.5% (IQR, 30.5-41.4%) in biopsy-confirmed TCMR. At least one methylation locus appeared among the five highest-ranked features in 87 of 89 reports (Supplementary Figure 7).

**References**

1.	Shen SY, Burgener JM, Bratman SV, De Carvalho DD. Preparation of cfMeDIP-seq libraries for methylome profiling of plasma cell-free DNA. *Nat Protoc*. 2019;14(10):2749-2780. doi:10.1038/s41596-019-0202-2

2.	Vaisvila R, Ponnaluri VKC, Sun Z, et al. Enzymatic methyl sequencing detects DNA methylation at single-base resolution from picograms of DNA. *Genome Res*. 31(7):1280-1289. doi:10.1101/gr.266551.120

3.	Kim H, Sim M, Park N, Kwon K, Kim J, Kim J. msPIPE: a pipeline for the analysis and visualization of whole-genome bisulfite sequencing data. *BMC Bioinformatics*. 2022;23(1):383.

4.	Krueger F, Andrews SR. Bismark: a flexible aligner and methylation caller for Bisulfite-Seq applications. *bioinformatics*. 2011;27(11):1571-1572.

5.	Yecies JL, Zhang HH, Menon S, et al. Akt Stimulates Hepatic SREBP1c and Lipogenesis through Parallel mTORC1-Dependent and Independent Pathways. *Cell Metab*. 2011;14(1):21-32. doi:10.1016/j.cmet.2011.06.002

**Supplementary Figure Legends**

**Supplementary Figure 1.** Enrichment analysis with MEDIPS. Violin plots show the median and interquartile range of cfMeDIP-seq read saturation and enrichment in CG, C, and G regions across TCMR, MASH-LT, and CTRL-LT. P-values shown on each panel are pairwise Mann-Whitney comparisons; the three-group Kruskal-Wallis test was significant in all panels. TCMR showed significantly higher enrichment than CTRL-LT. Downstream analyses used depth-normalized data (RPKM, log₂CPM) to account for these differences.

**Supplementary Figure 2.** Genomic distribution of differentially methylated regions (DMRs) across graft-injury comparisons. Stacked bar plots show DMR counts by genomic context (promoter, intron, intergenic) and direction of methylation change (hypermethylated, red; hypomethylated, blue); direction is defined relative to the first group in each comparison. (A) TCMR vs CTRL-LT (13,587 DMRs at q < 0.05; 45,677 at p ≤ 0.001), predominantly hypermethylated and concentrated in intronic (8,365 hyper / 396 hypo) and intergenic (3,565 / 803) regions, with few promoter changes (450 / 8). (B) MASH-LT vs CTRL-LT (4,526 DMRs at p ≤ 0.001; none at q < 0.05), also predominantly hypermethylated (intron 2,635 / 198; intergenic 1,494 / 112; promoter 83 / 4). (C) MASH-LT vs TCMR (6,740 DMRs at p ≤ 0.001; none at q < 0.05), with hypomethylation predominating in intronic (332 / 2,470) and promoter (5 / 112) regions and a mixed intergenic pattern (2,292 / 1,529), indicating relative hypermethylation of TCMR. A total of 5,391,008 300-bp windows were tested per comparison.

**Supplementary Figure 3.** Shared and disease-specific pathway enrichment across graft-injury comparisons. Dot plot showing KEGG and Reactome pathway enrichment across DMR-associated gene sets for TCMR-specific, MASH-LT-specific, and shared graft injury signatures. Dot size represents the number of overlapping genes, and dot colour represents enrichment-adjusted P value, with darker red indicating stronger enrichment. Grey circles indicate that the selected pathway was not significantly enriched in that comparison. Cancer-, infection-, and neurodevelopmental pathway terms were excluded before visualization to focus on liver graft injury-relevant biology.

**Supplementary Figure 4**. Comparison of candidate classifiers for the methylation-only discovery model. Five-fold cross-validated performance of six classifiers: random forest (RF), XGBoost, elastic-net logistic regression (LogReg), support vector machine (SVM), a supervised-contrastive model (SupCon), and a single-branch neural network (ANN). Models were trained on Boruta-selected methylation windows, with feature selection repeated independently within each fold. Bars show the mean across folds and error bars the 95% confidence interval for AUROC, accuracy, macro-F1, precision, recall, and negative predictive value (NPV). Random forest had the highest mean AUROC (0.96), whereas XGBoost had the highest mean accuracy (0.83), precision (0.86), and NPV (0.92); XGBoost macro-F1 and recall were both 0.81. The overlapping confidence intervals indicate that the classifiers were statistically comparable at this cohort size. XGBoost (highlighted) was adopted based on its overall classification profile, regularized additive formulation, and interpretable class-specific feature attribution.

**Supplementary Figure 5.** Annotation of NMF components against the Loyfer methylome atlas. Clustered heatmap of the association between each of the 24 non-negative matrix factorization (NMF) components (rows) and cell-type-specific unmethylated regions for 39 human cell and tissue types (columns) from the Loyfer atlas. Cell colour denotes the bistochastic-normalized overlap (enrichment) score. Asterisks denote statistically significant enrichment (one-sided hypergeometric test, Benjamini–Hochberg FDR α = 0.10). Rows and columns are ordered by hierarchical clustering. Immune-enriched components (e.g., Comp20: Blood-Mono+Macro, Blood-T) and lineage-specific components define the cell-type scores used in the tissue-of-origin deconvolution.

**Supplementary Figure 6.** Concordance between plasma and liver-tissue methylation. Pairwise Pearson correlation heatmap across five TCMR patients with matched liver-tissue EM-seq (T-TCMR1–5) and plasma cfMeDIP-seq (P-TCMR1-5). Within-modality correlations were high (r ≈ 0.94-1.00), and plasma-tissue cross-correlations were moderate (r = 0.56-0.71), indicating that circulating cfDNA methylation reflects graft-tissue methylation.

**Supplementary Figure 7.** Methylation contribution to patient-level model explanations. Boxplots show, by biopsy diagnosis, the proportion of total absolute SHAP attribution contributed by the nine targeted methylation features in each of the 89 patients of the targeted-validation cohort. Attributions derive from the cross-validation fold model that did not observe the patient and therefore decompose the prediction reported for that patient.

**Supplementary Figure 8.** Association between targeted-locus methylation and time since transplantation. Methylation at each of the nine targeted loci is shown by time since transplantation and biopsy diagnosis. Overall, Spearman correlation coefficients (ρ), P values, and Benjamini-Hochberg FDR values are reported. chr14_amp2 and chr17_amp2 were associated with time since transplantation in the overall analysis, but not after accounting for diagnosis and multiple testing.

**Supplementary Figure 9.** Association between targeted-locus methylation and sample-storage duration. Methylation at each of the nine targeted loci is shown by sample-storage duration and biopsy diagnosis. Spearman correlation coefficients (ρ), P values, and Benjamini-Hochberg FDR values are reported. No locus was associated with sample-storage duration after multiple-testing correction.

**Supplementary Figure 10.** Comparison and robustness of reporting architectures. (A-B) The multi-agent workflow showed higher internal consistency, safety compliance, and completeness than the single-agent approach, whereas the single-agent approach had slightly higher grounding and protocol accuracy. (C-D) The LLM judge generally favoured the single-agent reports, which had fewer unsupported statements and contradictions and higher ratings for completeness, uncertainty expression, and reasoning quality. However, the judge evaluated only the presented reports and did not receive the model predictions, SHAP attributions, protocol information, or intermediate workflow outputs. Consequently, some workflow-derived information may have been classified as unsupported. (E) The single-agent approach incorporated the targeted update more often, whereas the multi-agent workflow produced faster and more localized revisions. (F) Removing the reasoning component had the greatest effect on the multi-agent workflow, substantially reducing internal consistency; removal of the other narrative components had smaller effects.

**Supplementary Tables**

**Supplementary Table 1. Patient characteristics stratified by cohort and graft phenotype.**

| **Characteristic** | **Discovery: CTRL-LT**  N = 45^1^ | **Discovery: MASH-LT**  N = 30^1^ | **Discovery: TCMR**  N = 50^1^ | **Validation: MASH-LT**  N = 34^1^ | **Validation: TCMR**  N = 55^1^ | **p-value**^2^ |
| --- | --- | --- | --- | --- | --- | --- |
| **Recipient age, years** |  |  |  |  |  | 0.019 |
| Median (Q1, Q3) | 53.0 (43.0, 61.0) | 58.0 (49.0, 63.0) | 50.0 (35.0, 61.0) | 59.0 (53.0, 66.0) | 55.0 (39.0, 64.0) |  |
| Unknown | 0 | 0 | 0 | 1 | 0 |  |
| **Sex** |  |  |  |  |  | 0.056 |
| F | 23 (51.1%) | 10 (33.3%) | 13 (26.0%) | 15 (45.5%) | 16 (29.1%) |  |
| M | 22 (48.9%) | 20 (66.7%) | 37 (74.0%) | 18 (54.5%) | 39 (70.9%) |  |
| Unknown | 0 | 0 | 0 | 1 | 0 |  |
| **BMI, kg/m²** |  |  |  |  |  | <0.001 |
| Median (Q1, Q3) | 25.3 (20.8, 29.6) | 32.0 (28.7, 36.1) | 25.0 (19.8, 28.3) | 31.0 (27.5, 36.0) | 26.1 (22.6, 31.1) |  |
| Unknown | 9 | 4 | 9 | 1 | 3 |  |
| **Diabetes** |  |  |  |  |  | <0.001 |
| No | 41 (91.1%) | 15 (50.0%) | 37 (74.0%) | 19 (59.4%) | 32 (59.3%) |  |
| Yes | 4 (8.9%) | 15 (50.0%) | 13 (26.0%) | 13 (40.6%) | 22 (40.7%) |  |
| Unknown | 0 | 0 | 0 | 2 | 1 |  |
| **Hemoglobin, g/L** |  |  |  |  |  | <0.001 |
| Median (Q1, Q3) | 126.0 (116.0, 138.0) | 136.5 (116.0, 144.0) | 117.0 (105.0, 134.0) | 134.0 (125.0, 149.0) | 112.0 (95.0, 122.0) |  |
| Unknown | 0 | 0 | 0 | 1 | 1 |  |
| **ALP, U/L** |  |  |  |  |  | <0.001 |
| Median (Q1, Q3) | 82.5 (66.0, 122.0) | 116.5 (84.0, 196.0) | 347.0 (187.0, 478.0) | 132.0 (86.0, 200.0) | 249.0 (148.0, 423.0) |  |
| Unknown | 3 | 0 | 0 | 1 | 0 |  |
| **ALT, U/L** |  |  |  |  |  | <0.001 |
| Median (Q1, Q3) | 20.0 (14.0, 26.0) | 56.0 (32.0, 133.0) | 171.5 (106.0, 304.0) | 64.0 (37.0, 110.0) | 119.0 (69.0, 266.0) |  |
| Unknown | 0 | 0 | 0 | 1 | 0 |  |
| **AST, U/L** |  |  |  |  |  | <0.001 |
| Median (Q1, Q3) | 21.0 (18.0, 29.0) | 43.0 (29.0, 71.0) | 94.0 (51.5, 179.5) | 45.0 (31.0, 68.0) | 70.0 (35.0, 117.0) |  |
| Unknown | 0 | 0 | 2 | 1 | 0 |  |
| **Creatinine, µmol/L** |  |  |  |  |  | 0.003 |
| Median (Q1, Q3) | 96.0 (82.0, 117.0) | 101.0 (89.0, 115.0) | 86.0 (64.0, 121.0) | 88.0 (76.0, 101.0) | 78.0 (64.0, 102.0) |  |
| Unknown | 0 | 0 | 0 | 1 | 0 |  |
| **Indication for transplant** |  |  |  |  |  | <0.001 |
| Alcohol | 5 (11.1%) | 1 (3.3%) | 6 (12.2%) | 7 (21.2%) | 10 (18.2%) |  |
| Autoimmune | 11 (24.4%) | 4 (13.3%) | 17 (34.7%) | 3 (9.1%) | 14 (25.5%) |  |
| HCC | 2 (4.4%) | 9 (30.0%) | 8 (16.3%) | 6 (18.2%) | 13 (23.6%) |  |
| MASH | 8 (17.8%) | 11 (36.7%) | 3 (6.1%) | 14 (42.4%) | 8 (14.5%) |  |
| Other | 12 (26.7%) | 3 (10.0%) | 5 (10.2%) | 2 (6.1%) | 9 (16.4%) |  |
| Viral | 7 (15.6%) | 2 (6.7%) | 10 (20.4%) | 1 (3.0%) | 1 (1.8%) |  |
| Unknown | 0 | 0 | 1 | 1 | 0 |  |
| **Immunosuppression regimen** |  |  |  |  |  | 0.277 |
| CNI | 38 (84.4%) | 24 (80.0%) | 42 (84.0%) | 31 (93.9%) | 53 (96.4%) |  |
| mTOR | 1 (2.2%) | 2 (6.7%) | 2 (4.0%) | 0 (0.0%) | 0 (0.0%) |  |
| CNI + mTOR | 6 (13.3%) | 4 (13.3%) | 6 (12.0%) | 2 (6.1%) | 2 (3.6%) |  |
| None | 0 (0.0%) | 0 (0.0%) | 0 (0.0%) | 0 (0.0%) | 0 (0.0%) |  |
| Unknown | 0 | 0 | 0 | 1 | 0 |  |
| **Time from transplant to sampling, days** |  |  |  |  |  | <0.001 |
| Median (Q1, Q3) | 1,363.0 (522.0, 4,537.0) | 1,214.0 (495.0, 1,817.0) | 160.5 (44.0, 1,144.0) | 1,183.0 (820.0, 2,095.0) | 470.5 (90.0, 714.0) |  |
| Unknown | 0 | 0 | 0 | 1 | 1 |  |
| ^1^n (%) | | | | | | |
| ^2^Continuous variables were compared using the Kruskal-Wallis test. Categorical variables were compared using Pearson's chi-square test with simulated p values based on 10,000 replicates. | | | | | | |

**Supplementary Table 2. Injury-phenotype-only comparison of discovery and validation cohorts.**

| **Characteristic** | **Discovery injury phenotypes**  N = 80^1^ | **Validation injury phenotypes**  N = 89^1^ | **p-value**^2^ |
| --- | --- | --- | --- |
| **Center** |  |  | <0.001 |
| Hannover | 40 (50.0%) | 0 (0.0%) |  |
| UHN | 40 (50.0%) | 89 (100.0%) |  |
| **Graft phenotype** |  |  | >0.999 |
| MASH-LT | 30 (37.5%) | 34 (38.2%) |  |
| TCMR | 50 (62.5%) | 55 (61.8%) |  |
| **Recipient age, years** |  |  | 0.043 |
| Median (Q1, Q3) | 53.0 (42.5, 61.5) | 56.0 (47.0, 64.0) |  |
| Unknown | 0 | 1 |  |
| **Sex** |  |  | 0.420 |
| F | 23 (28.8%) | 31 (35.2%) |  |
| M | 57 (71.3%) | 57 (64.8%) |  |
| Unknown | 0 | 1 |  |
| **BMI, kg/m²** |  |  | 0.466 |
| Median (Q1, Q3) | 27.7 (23.4, 32.9) | 28.5 (24.8, 32.3) |  |
| Unknown | 13 | 4 |  |
| **Diabetes** |  |  | 0.527 |
| No | 52 (65.0%) | 51 (59.3%) |  |
| Yes | 28 (35.0%) | 35 (40.7%) |  |
| Unknown | 0 | 3 |  |
| **Hemoglobin, g/L** |  |  | 0.321 |
| Median (Q1, Q3) | 122.0 (108.5, 139.0) | 118.0 (102.0, 135.0) |  |
| Unknown | 0 | 2 |  |
| **ALP, U/L** |  |  | 0.541 |
| Median (Q1, Q3) | 212.5 (111.5, 410.5) | 189.0 (121.0, 378.0) |  |
| Unknown | 0 | 1 |  |
| **ALT, U/L** |  |  | 0.243 |
| Median (Q1, Q3) | 129.5 (56.0, 202.0) | 99.0 (47.5, 220.5) |  |
| Unknown | 0 | 1 |  |
| **AST, U/L** |  |  | 0.134 |
| Median (Q1, Q3) | 66.5 (38.0, 136.0) | 54.5 (33.5, 104.0) |  |
| Unknown | 2 | 1 |  |
| **Creatinine, µmol/L** |  |  | 0.050 |
| Median (Q1, Q3) | 92.0 (72.0, 118.0) | 82.0 (67.5, 101.5) |  |
| Unknown | 0 | 1 |  |
| **Indication for transplant** |  |  | 0.018 |
| Alcohol | 7 (8.9%) | 17 (19.3%) |  |
| Autoimmune | 21 (26.6%) | 17 (19.3%) |  |
| HCC | 17 (21.5%) | 19 (21.6%) |  |
| MASH | 14 (17.7%) | 22 (25.0%) |  |
| Other | 8 (10.1%) | 11 (12.5%) |  |
| Viral | 12 (15.2%) | 2 (2.3%) |  |
| Unknown | 1 | 1 |  |
| **Immunosuppression regimen** |  |  | 0.008 |
| CNI | 66 (82.5%) | 84 (95.5%) |  |
| mTOR | 4 (5.0%) | 0 (0.0%) |  |
| CNI + mTOR | 10 (12.5%) | 4 (4.5%) |  |
| None | 0 (0.0%) | 0 (0.0%) |  |
| Unknown | 0 | 1 |  |
| **Time from transplant to sampling, days** |  |  | 0.126 |
| Median (Q1, Q3) | 433.0 (87.5, 1,546.5) | 665.0 (379.0, 1,734.0) |  |
| Unknown | 0 | 2 |  |
| ^1^n (%) | | | |
| ^2^Continuous variables were compared using the Wilcoxon rank-sum test. Categorical variables were compared using Pearson's chi-square test with simulated p values based on 10,000 replicates. | | | |
