## Supplementary figures and images for "GraftScope: Integrating Cell-Free DNA Methylation with Multi-Agent Clinical Reasoning for Diagnosis of Liver Graft Injury"

### Supplemental Figure 1

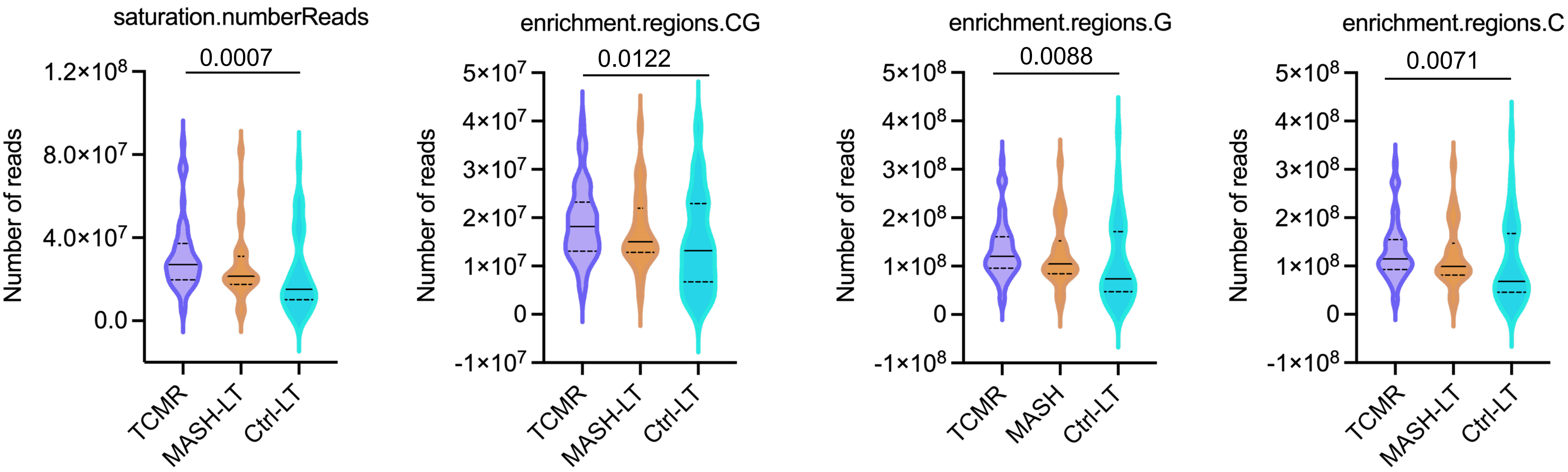

saturation.numberReads
0.0007
Number of reads
$1.2×10^8$
$8.0×10^7$
$4.0×10^7$
0.0
TCMR
MASH-LT
Ctrl-LT

enrichment.regions.CG
0.0122
Number of reads
$5×10^7$
$4×10^7$
$3×10^7$
$2×10^7$
$1×10^7$
0
$-1×10^7$
TCMR
MASH-LT
Ctrl-LT

enrichment.regions.G
0.0088
Number of reads
$5×10^8$
$4×10^8$
$3×10^8$
$2×10^8$
$1×10^8$
0
$-1×10^8$
TCMR
MASH
Ctrl-LT

enrichment.regions.C
0.0071
Number of reads
$5×10^8$
$4×10^8$
$3×10^8$
$2×10^8$
$1×10^8$
0
$-1×10^8$
TCMR
MASH-LT
Ctrl-LT

### Supplemental Figure 2

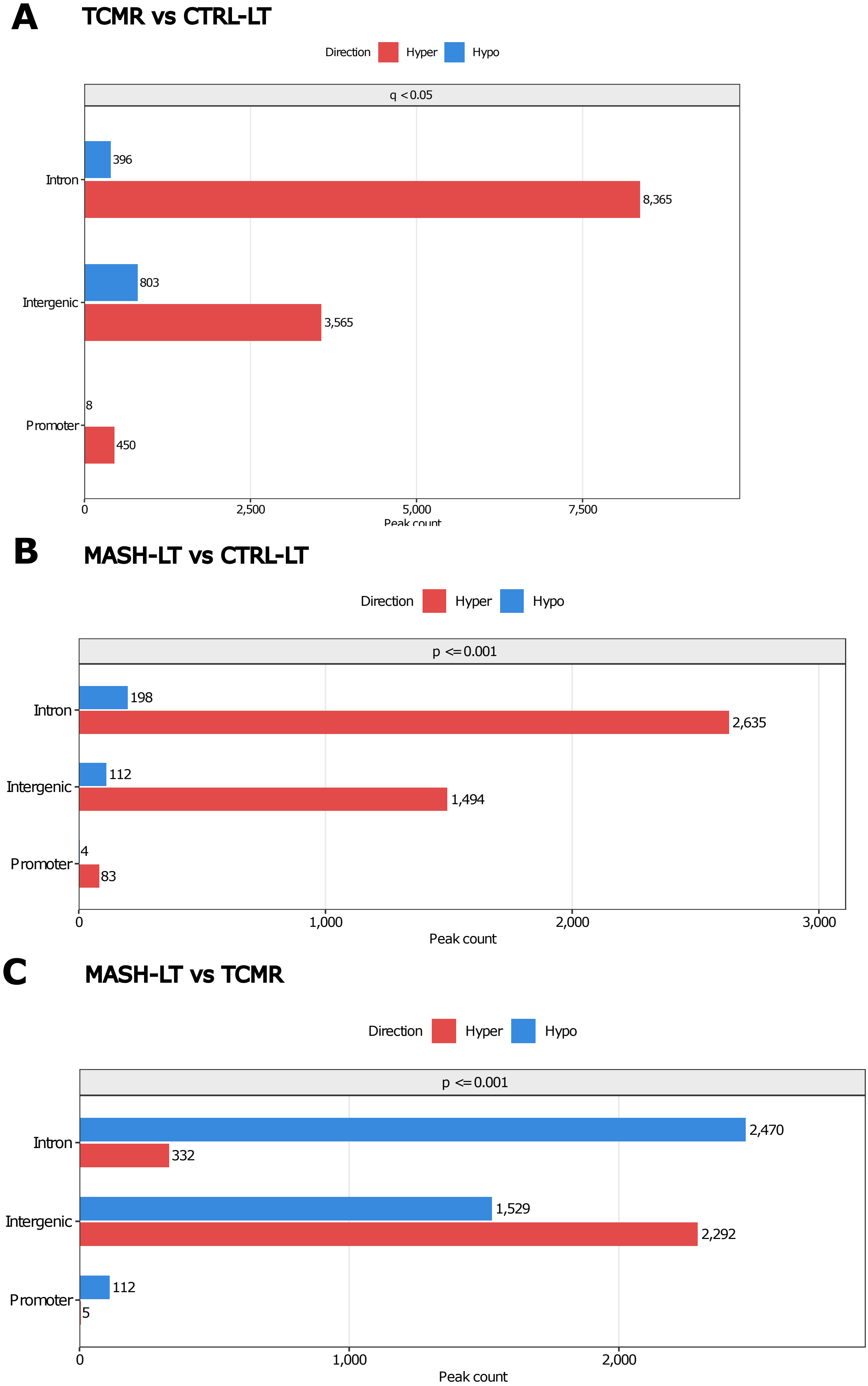

A
TCMR vs CTRL-LT
Direction
Hyper
Hypo
q <0.05
Intron
396
8,365
Intergenic
803
3,565
Promoter
8
450
0
2,500
5,000
7,500
Peak count
B
MASH-LT vs CTRL-LT
Direction
Hyper
Hypo
p <=0.001
Intron
198
2,635
Intergenic
112
1,494
Promoter
4
83
0
1,000
2,000
3,000
Peak count
C
MASH-LT vs TCMR
Direction
Hyper
Hypo
p <=0.001
Intron
2,470
332
Intergenic
1,529
2,292
Promoter
112
5
0
1,000
2,000
Peak count

### Supplemental Figure 3

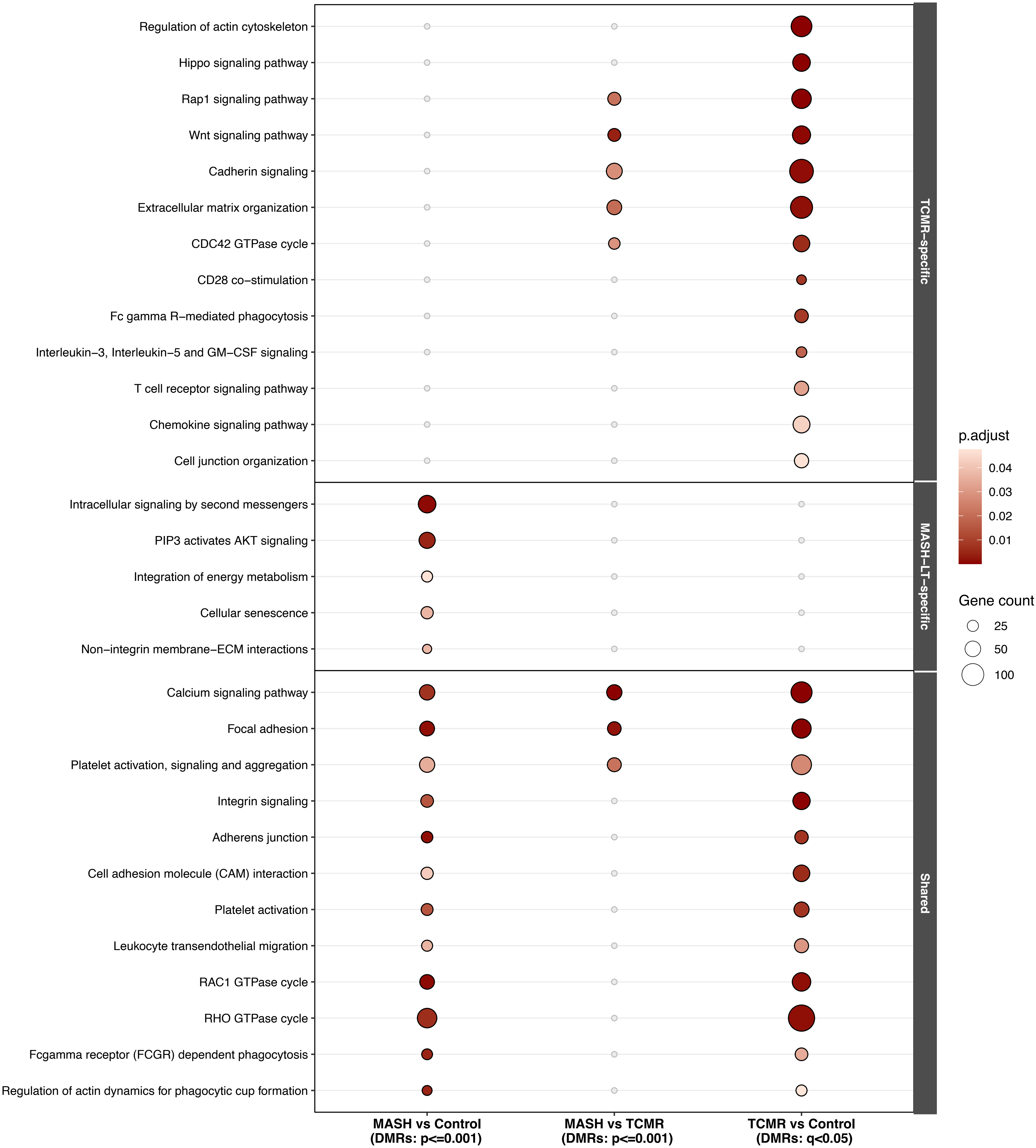

Regulation of actin cytoskeleton
Hippo signaling pathway
Rap1 signaling pathway
Wnt signaling pathway
Cadherin signaling
Extracellular matrix organization
CDC42 GTPase cycle
CD28 co−stimulation
Fc gamma R−mediated phagocytosis
Interleukin−3, Interleukin−5 and GM−CSF signaling
T cell receptor signaling pathway
Chemokine signaling pathway
Cell junction organization
TCMR−specific
Intracellular signaling by second messengers
PIP3 activates AKT signaling
Integration of energy metabolism
Cellular senescence
Non−integrin membrane−ECM interactions
MASH−LT−specific
Calcium signaling pathway
Focal adhesion
Platelet activation, signaling and aggregation
Integrin signaling
Adherens junction
Cell adhesion molecule (CAM) interaction
Platelet activation
Leukocyte transendothelial migration
RAC1 GTPase cycle
RHO GTPase cycle
Fcgamma receptor (FCGR) dependent phagocytosis
Regulation of actin dynamics for phagocytic cup formation
Shared
MASH vs Control (DMRs: p<=0.001)
MASH vs TCMR (DMRs: p<=0.001)
TCMR vs Control (DMRs: q<0.05)
p.adjust
0.04
0.03
0.02
0.01
Gene count
25
50
100

### Supplemental Figure 4

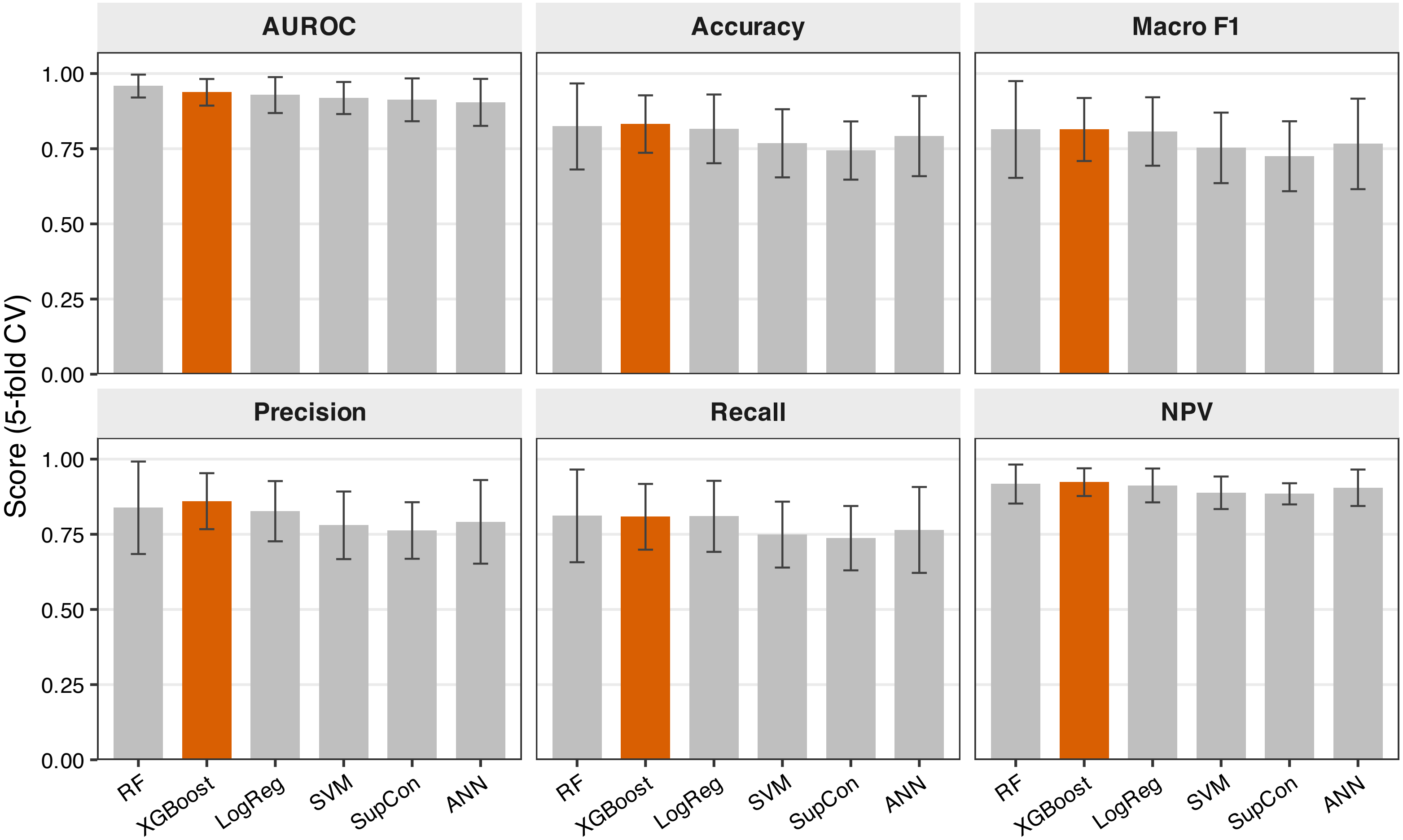

Score (5-fold CV)
AUROC
Accuracy
Macro F1
1.00
0.75
0.50
0.25
0.00
Precision
Recall
NPV
1.00
0.75
0.50
0.25
0.00
RF
XGBoost
LogReg
SVM
SupCon
ANN
RF
XGBoost
LogReg
SVM
SupCon
ANN
RF
XGBoost
LogReg
SVM
SupCon
ANN

### Supplemental Figure 5

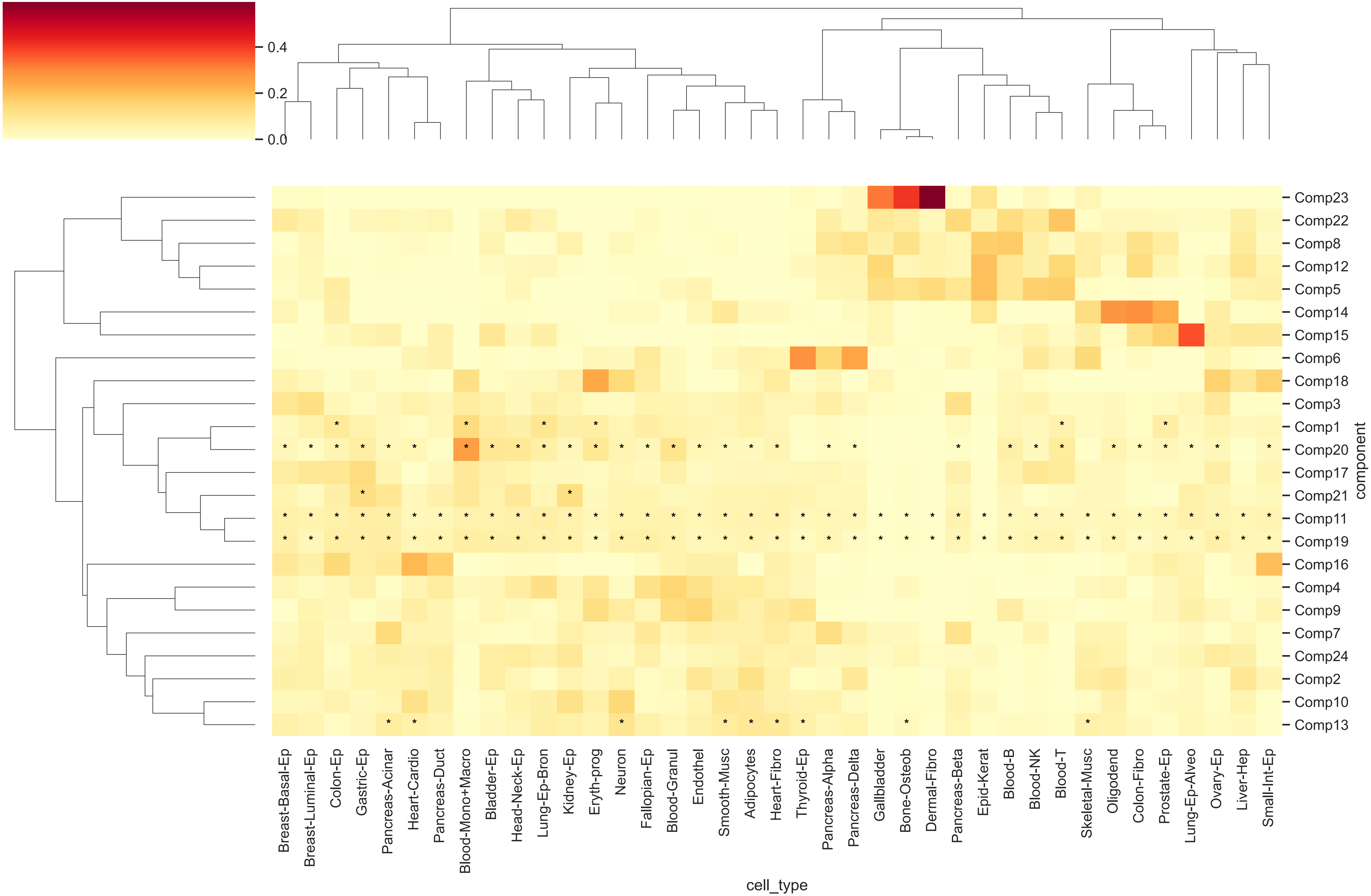

0.4
0.2
0.0
Comp23
Comp22
Comp8
Comp12
Comp5
Comp14
Comp15
Comp6
Comp18
Comp3
Comp1
Comp20
Comp17
Comp21
Comp11
Comp19
Comp16
Comp4
Comp9
Comp7
Comp24
Comp2
Comp10
Comp13
component
Breast-Basal-Ep
Breast-Luminal-Ep
Colon-Ep
Gastric-Ep
Pancreas-Acinar
Heart-Cardio
Pancreas-Duct
Blood-Mono+Macro
Bladder-Ep
Head-Neck-Ep
Lung-Ep-Bron
Kidney-Ep
Eryth-prog
Neuron
Fallopian-Ep
Blood-Granul
Endothel
Smooth-Musc
Adipocytes
Heart-Fibro
Thyroid-Ep
Pancreas-Alpha
Pancreas-Delta
Gallbladder
Bone-Osteob
Dermal-Fibro
Pancreas-Beta
Epid-Kerat
Blood-B
Blood-NK
Blood-T
Skeletal-Musc
Oligodend
Colon-Fibro
Prostate-Ep
Lung-Ep-Alveo
Ovary-Ep
Liver-Hep
Small-Int-Ep
cell_type

### Supplemental Figure 6

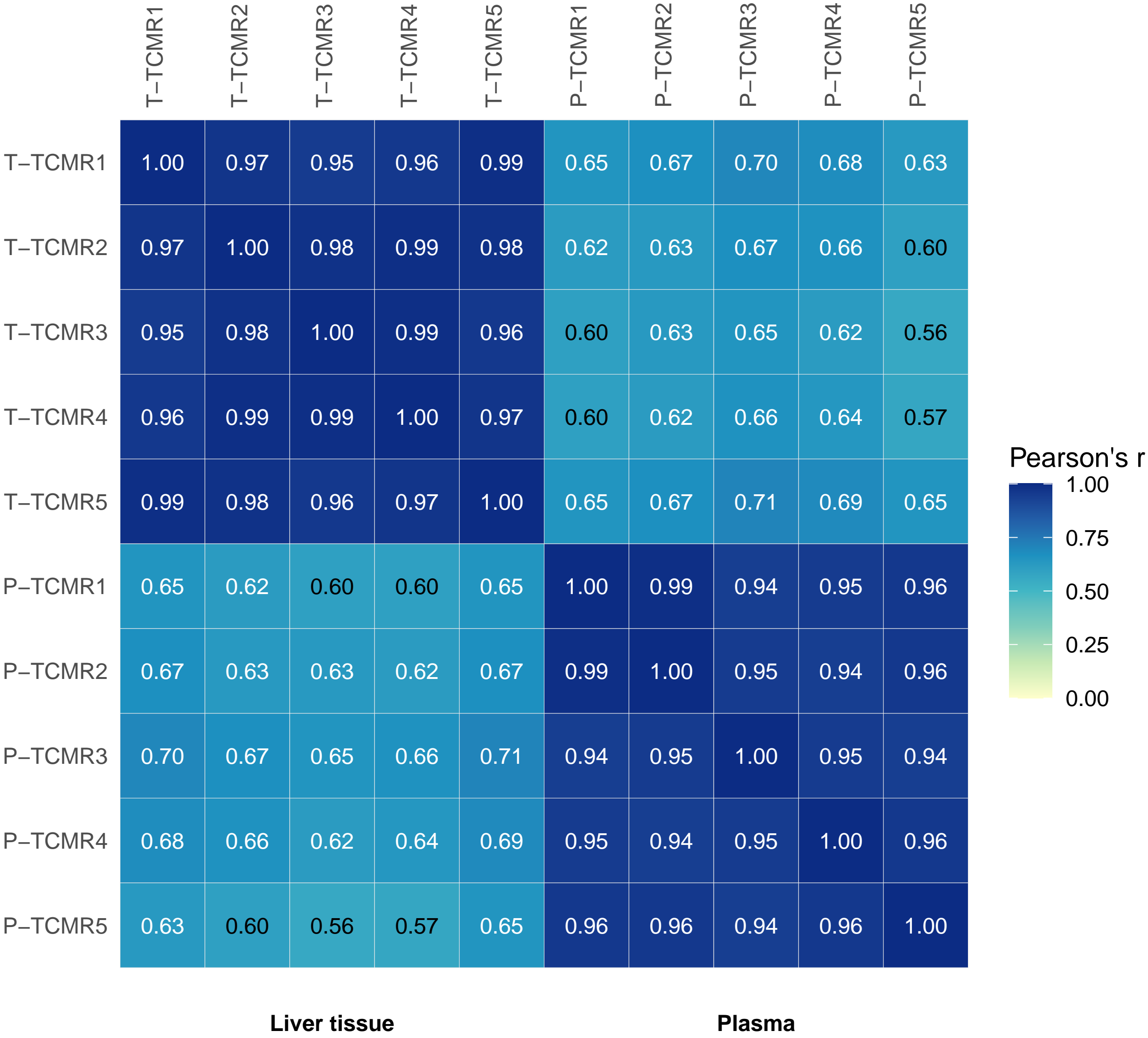

T–TCMR1 T–TCMR2 T–TCMR3 T–TCMR4 T–TCMR5 P–TCMR1 P–TCMR2 P–TCMR3 P–TCMR4 P–TCMR5
T–TCMR1 1.00 0.97 0.95 0.96 0.99 0.65 0.67 0.70 0.68 0.63
T–TCMR2 0.97 1.00 0.98 0.99 0.98 0.62 0.63 0.67 0.66 0.60
T–TCMR3 0.95 0.98 1.00 0.99 0.96 0.60 0.63 0.65 0.62 0.56
T–TCMR4 0.96 0.99 0.99 1.00 0.97 0.60 0.62 0.66 0.64 0.57
T–TCMR5 0.99 0.98 0.96 0.97 1.00 0.65 0.67 0.71 0.69 0.65
P–TCMR1 0.65 0.62 0.60 0.60 0.65 1.00 0.99 0.94 0.95 0.96
P–TCMR2 0.67 0.63 0.63 0.62 0.67 0.99 1.00 0.95 0.94 0.96
P–TCMR3 0.70 0.67 0.65 0.66 0.71 0.94 0.95 1.00 0.95 0.94
P–TCMR4 0.68 0.66 0.62 0.64 0.69 0.95 0.94 0.95 1.00 0.96
P–TCMR5 0.63 0.60 0.56 0.57 0.65 0.96 0.96 0.94 0.96 1.00
Liver tissue
Plasma
Pearson's r
1.00
0.75
0.50
0.25
0.00

### Supplemental Figure 7

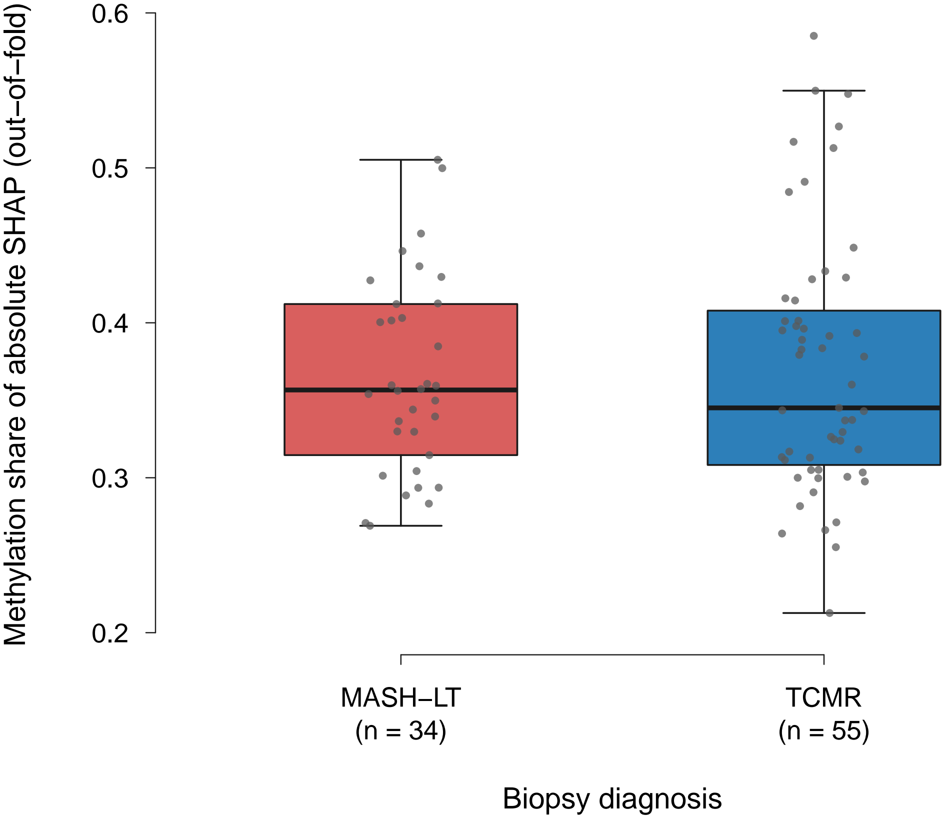

Methylation share of absolute SHAP (out−of−fold)
0.6
0.5
0.4
0.3
0.2
MASH−LT
(n = 34)
TCMR
(n = 55)
Biopsy diagnosis

### Supplemental Figure 8

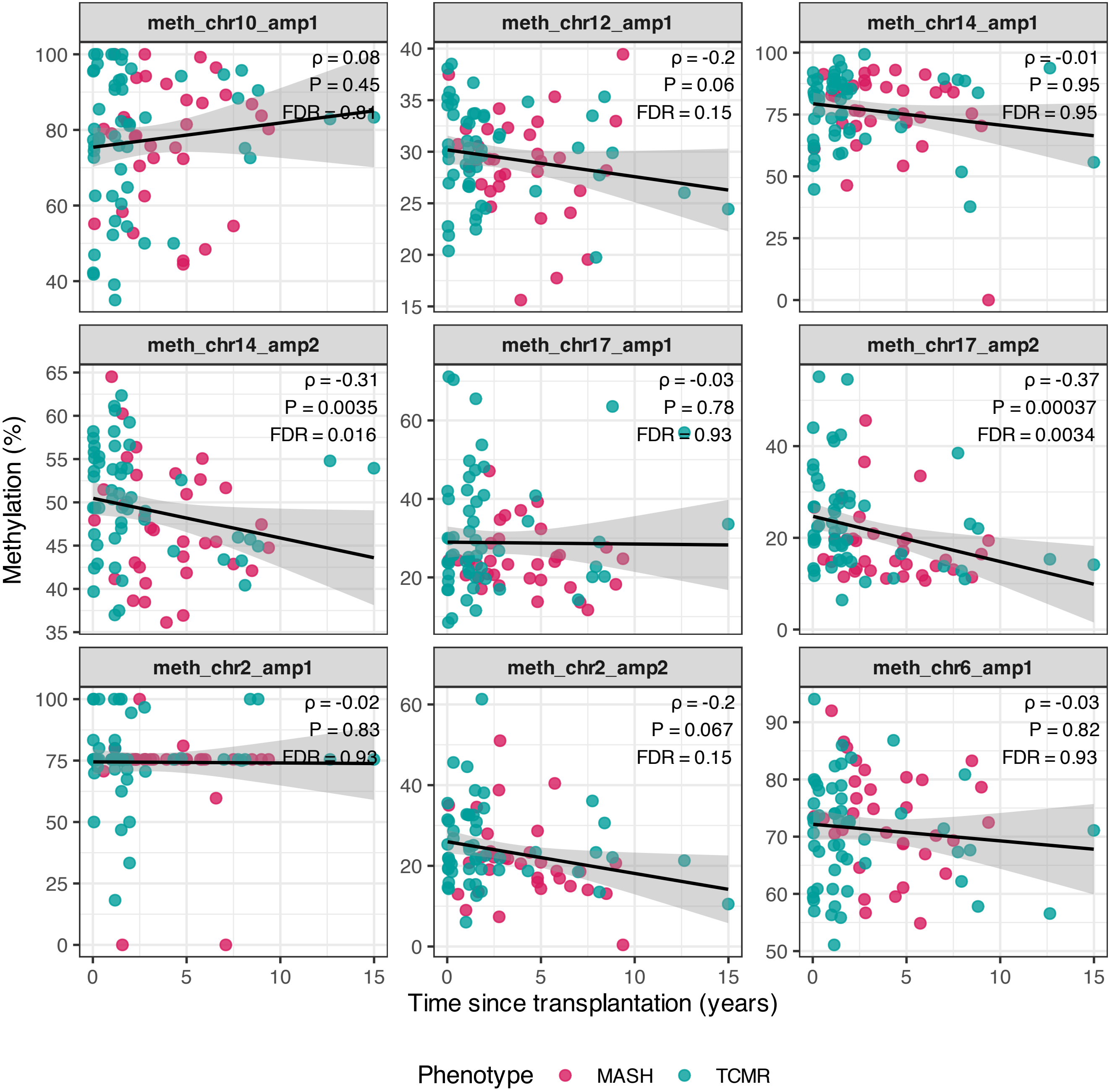

Methylation (%)
meth_chr10_amp1
ρ = 0.08
P = 0.45
FDR = 0.81
100
80
60
40
meth_chr12_amp1
ρ = -0.2
P = 0.06
FDR = 0.15
40
35
30
25
20
15
meth_chr14_amp1
ρ = -0.01
P = 0.95
FDR = 0.95
100
75
50
25
0
meth_chr14_amp2
ρ = -0.31
P = 0.0035
FDR = 0.016
65
60
55
50
45
40
35
meth_chr17_amp1
ρ = -0.03
P = 0.78
FDR = 0.93
60
40
20
meth_chr17_amp2
ρ = -0.37
P = 0.00037
FDR = 0.0034
40
20
0
meth_chr2_amp1
ρ = -0.02
P = 0.83
FDR = 0.93
100
75
50
25
0
0 5 10 15
meth_chr2_amp2
ρ = -0.2
P = 0.067
FDR = 0.15
60
40
20
0
0 5 10 15
meth_chr6_amp1
ρ = -0.03
P = 0.82
FDR = 0.93
90
80
70
60
50
0 5 10 15
Time since transplantation (years)
Phenotype
MASH
TCMR

### Supplemental Figure 9

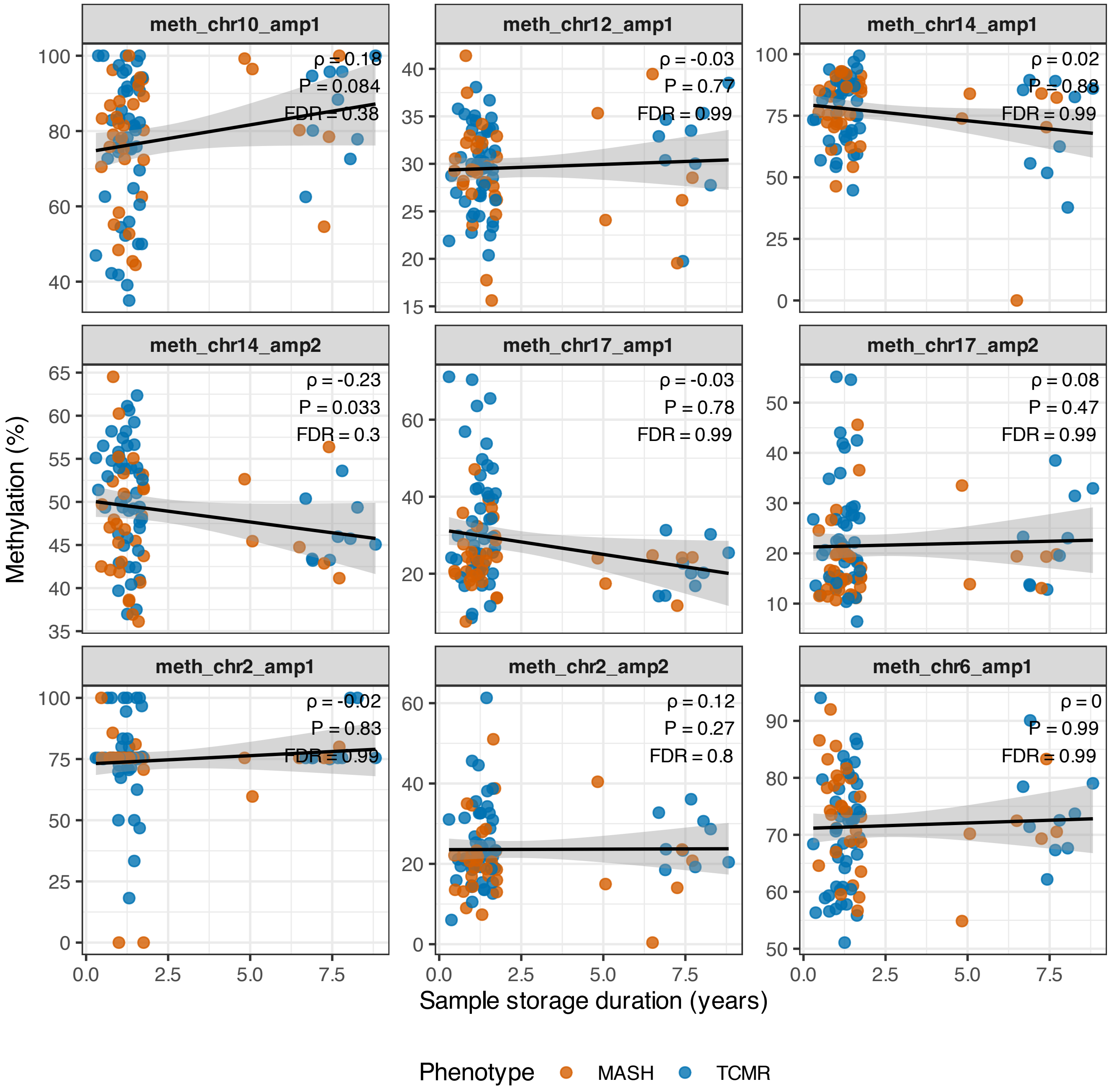


Methylation (%)
meth_chr10_amp1
ρ = 0.18
P = 0.084
FDR = 0.38
100
80
60
40
meth_chr12_amp1
ρ = -0.03
P = 0.77
FDR = 0.99
40
35
30
25
20
15
meth_chr14_amp1
ρ = 0.02
P = 0.88
FDR = 0.99
100
75
50
25
0
meth_chr14_amp2
ρ = -0.23
P = 0.033
FDR = 0.3
65
60
55
50
45
40
35
meth_chr17_amp1
ρ = -0.03
P = 0.78
FDR = 0.99
60
40
20
meth_chr17_amp2
ρ = 0.08
P = 0.47
FDR = 0.99
50
40
30
20
10
meth_chr2_amp1
ρ = -0.02
P = 0.83
FDR = 0.99
100
75
50
25
0
0.0 2.5 5.0 7.5
meth_chr2_amp2
ρ = 0.12
P = 0.27
FDR = 0.8
60
40
20
0
0.0 2.5 5.0 7.5
meth_chr6_amp1
ρ = 0
P = 0.99
FDR = 0.99
90
80
70
60
50
0.0 2.5 5.0 7.5
Sample storage duration (years)
Phenotype
MASH
TCMR

### Supplemental Figure 10

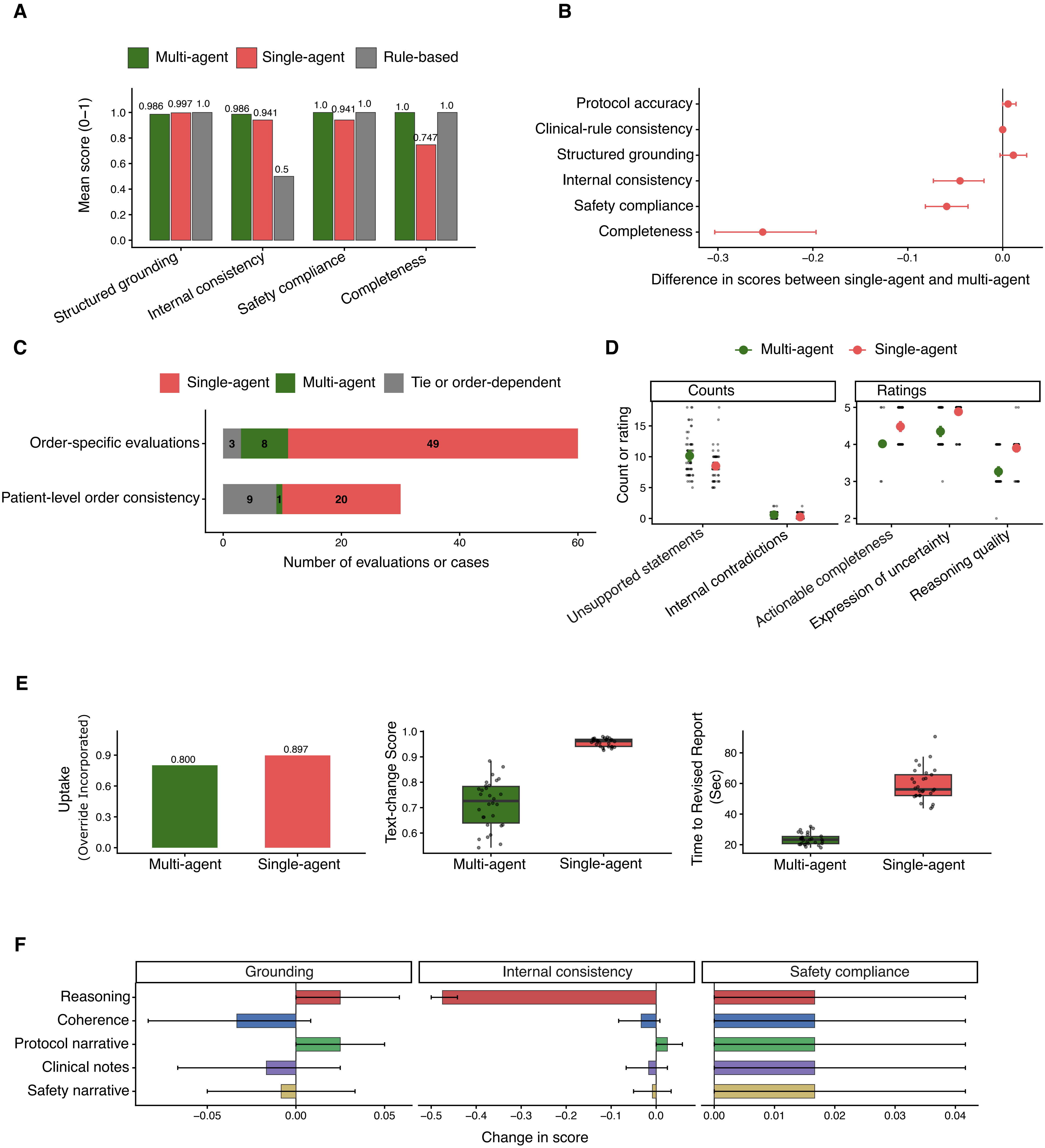

A
Multi-agent
Single-agent
Rule-based
Mean score (0−1)
1.0
0.8
0.6
0.4
0.2
0.0
0.986
0.997
1.0
0.986
0.941
0.5
1.0
0.941
1.0
1.0
0.747
1.0
Structured grounding
Internal consistency
Safety compliance
Completeness
B
Protocol accuracy
Clinical-rule consistency
Structured grounding
Internal consistency
Safety compliance
Completeness
−0.3
−0.2
−0.1
0.0
Difference in scores between single-agent and multi-agent
C
Single-agent
Multi-agent
Tie or order-dependent
Order-specific evaluations
3
8
49
Patient-level order consistency
9
1
20
0
20
40
60
Number of evaluations or cases
D
Multi-agent
Single-agent
Counts
Ratings
Count or rating
15
10
5
0
5
4
3
2
Unsupported statements
Internal contradictions
Actionable completeness
Expression of uncertainty
Reasoning quality
E
Uptake
(Override Incorporated)
0.9
0.6
0.3
0.0
0.800
0.897
Multi-agent
Single-agent
Text-change Score
1.0
0.9
0.8
0.7
0.6
Multi-agent
Single-agent
Time to Revised Report
(Sec)
80
60
40
20
Multi-agent
Single-agent
F
Grounding
Internal consistency
Safety compliance
Reasoning
Coherence
Protocol narrative
Clinical notes
Safety narrative
−0.05
0.00
0.05
−0.5
−0.4
−0.3
−0.2
−0.1
0.0
0.00
0.01
0.02
0.03
0.04
Change in score
